# Agentic vs Conventional Retrieval-Augmented Generation for Recommending Support Resources in Cancer Navigation

**DOI:** 10.64898/2026.12.21.26371203

**Authors:** Yuci Zhang, Emrul Hasan, Wei Zhou, Devon Poznanski, Margaret Ng, Chris Rauscher, Raymond T. Ng, Alan Bates, Srinivas Raman, Jacqueline L. Bender, Olivia Cook, John-Jose Nunez

## Abstract

**Importance:** People with cancer and their caregivers often struggle to identify appropriate resources. Artificial intelligence (AI)-based navigation assistants offer a scalable approach, but published cancer chatbots each cover 1 cancer type and draw on up to 144 resources; an assistant for any type of cancer must choose among many more.

**Objective:** To evaluate whether an agentic retrieval-augmented generation (RAG) assistant that considers cancer type and phase of care recommends resources accurately and consistently.

**Design:** This cross-sectional study evaluated the assistant and its design components.

**Setting:** BC Cancer, British Columbia, Canada, October 2025 to December 2026.

**Participants:** One hundred patient inquiries to the BC Cancer Library, reworded to remove identifying details, each linked to appropriate resources in a hand-curated knowledge base of 888 resources across cancer types. To test robustness to wording, we generated 400 rephrased questions after the pipeline was frozen, at 3 reading levels and as search-style queries (keywords with abbreviations and typos).

**Exposures:** The agentic assistant vs conventional RAG. Design components: large language model (LLM)-inferred navigation-site and journey-phase filters, example patient questions, and LLM-based verification.

**Main Outcomes and Measures:** The primary outcome was Recall@3 (proportion of appropriate resources among the top 3 recommendations). Secondary outcomes were Recall@5, Hit@1 (an appropriate resource ranked first), and the change in Recall@3 for rephrased questions (prespecified margin, 5 percentage points).

**Results:** Across 100 questions, the agentic assistant outperformed conventional RAG (Recall@3, 84.7% vs 64.0%; difference, 20.7 percentage points; 95% CI, 15.0-26.3; Recall@5,

80.8% vs 58.6%; Hit@1, 92.0% vs 79.0%). LLM-based verification yielded the largest improvement (7.3 percentage points; 95% CI, 2.0-12.7). Accuracy remained consistent at low and medium reading levels (changes, −1.3 and −0.6 percentage points), but consistency was not established at a high reading level (−2.3 percentage points; 95% CI, −5.8 to 0.9) or for search-style queries (−6.9 percentage points; 95% CI, −11.0 to −3.0).

**Conclusions and Relevance:** In this cross-sectional study, an agentic RAG assistant choosing among 888 vetted resources across cancer types outperformed conventional RAG and ranked an appropriate resource first for 92% of questions. Such assistants could help extend navigation services and apply to other areas of health care that match patients to many resources.

## Introduction

People with cancer and their caregivers often face challenges in identifying resources that address their individual needs, including psychological support, financial assistance, and treatment-related information.^1,2^ Although patient navigators help patients and caregivers access these resources, navigation services are labor intensive and not uniformly available.^3^ Conversational artificial intelligence (AI), such as chatbots, could complement these services, or offer support when navigators are unavailable, with timely and personalized resource recommendations, but its responses may contain inaccurate or misleading information.

Retrieval-augmented generation (RAG; glossary in eAppendix in Supplement 1) can mitigate these limitations by grounding generated responses in information retrieved from selected sources, such as resources approved by cancer care organizations.^4–6^ In a previous evaluation of commercial chatbot (ChatGPT) responses to cancer treatment questions, 35 of 102 responses (34.3%) included at least 1 recommendation that was not concordant with clinical guidelines.^7^ Similar concerns have been reported in cancer survivorship and supportive care.^8^

However, access to such information alone does not ensure that recommended resources are appropriate for individual patient needs. Cancer chatbots that report knowledge base size each cover 1 cancer type or syndrome, with 8 to 144 items.^6,9–11^ An assistant for people with any type of cancer must instead choose among hundreds of resources, many of them tumor-agnostic. In our previous evaluation of a RAG-based assistant at BC Cancer, the highest-ranked of 853 resources was appropriate for only 64.0% of patient questions, with an earlier reference standard and pipeline.^12^ Key limitations included inadequate prioritization of relevant resources, limited consideration of patients’ navigation site (tumor group) and journey phase, and the inability to reassess recommendations when retrieval was unsuccessful.

Agentic RAG, which we define as RAG in which large language models (LLMs) have more autonomy, making judgments across several steps instead of answering in a single pass, may address these limitations: the LLM can interpret patient questions and verify the relevance of retrieved resources before making recommendations. Although these approaches have shown promise in general-purpose and clinical applications,^13–16^ their effectiveness in cancer care navigation remains unclear. Furthermore, evaluations of AI systems often focus on overall performance, providing limited insight into which design components contribute to accuracy.^17^ Whether these systems can consistently identify appropriate resources when patients express the same needs in different ways also remains poorly understood.

In this cross-sectional study, we developed an agentic RAG navigation assistant to provide people with any type of cancer and their caregivers with resources relevant to their individual needs. We aimed to evaluate whether an agentic architecture improves personalized resource recommendation accuracy over a conventional RAG approach and how consistently it performs when questions are worded in different ways. We also examined the contribution of each design component and compared the assistant with a commercial chatbot given the same resources. We hypothesized that agentic steps would improve accuracy in recommending from a large knowledge base, a challenge not unique to oncology, and that accuracy would remain consistent when questions were rephrased.

## Methods

We conducted this cross-sectional study at BC Cancer and the University of British Columbia, Canada, from October 2025 to December 2026. The University of British Columbia– BC Cancer Research Ethics Board approved the study (H25-03615) and waived informed consent for the secondary use of deidentified library inquiries. The study followed the TRIPOD-LLM reporting guideline;^18^ the CHART guideline^19^ did not apply because we did not evaluate the assistant’s generated answers.

### Knowledge Base and Development Set

The knowledge base is a hand-curated set of 888 care resources across cancer types from BC Cancer library materials, patient partner recommendations, and clinically endorsed provincial or national directories, each vetted by the BC Cancer Library or the Canadian Cancer Society.

Each resource had a human-written description and metadata, including navigation site, journey phase,^20^ supportive care needs,^21^ and location. Librarians, clinicians, researchers, and patient partners reviewed the knowledge base. The development set comprised 100 questions adapted from inquiries to the BC Cancer Library WebQuery service (purposive sample; eMethods 1 in Supplement 1). In our previous study,^12^ each question was rewritten to protect privacy, with identifying details changed while preserving its intent. Each question was then linked to resources that would help the person asking (reference resources), based on navigation site, information or service needed, and, where relevant, location. Two patient partners (M.N., C.R.) reviewed the questions and linked resources and suggested further resources for the knowledge base, and a clinical expert (J.-J.N.) verified them. The same clinical expert later expanded these links into a reference standard. All results use the final version, frozen on October 21, 2026 (Table 1).

**Table 1.**
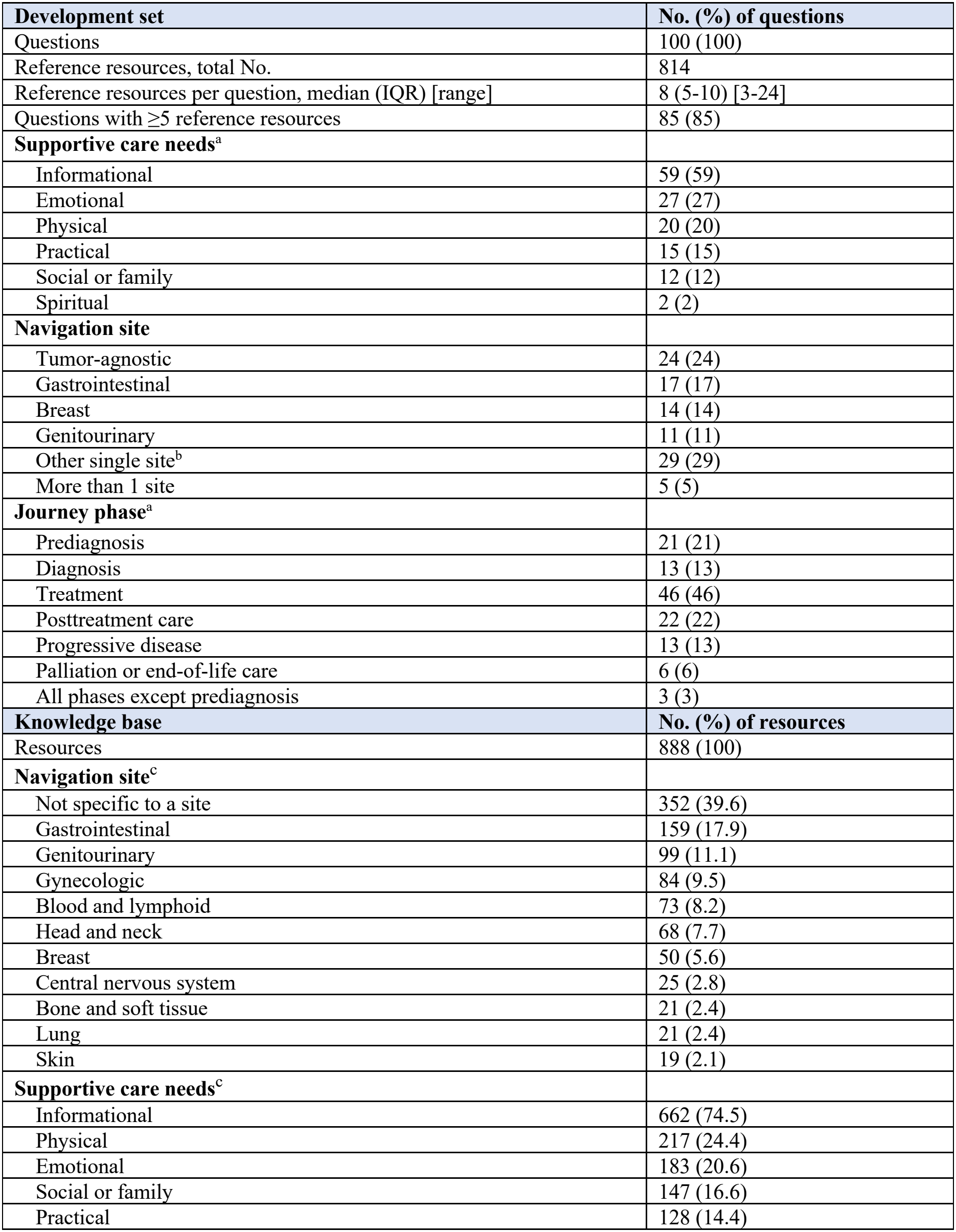
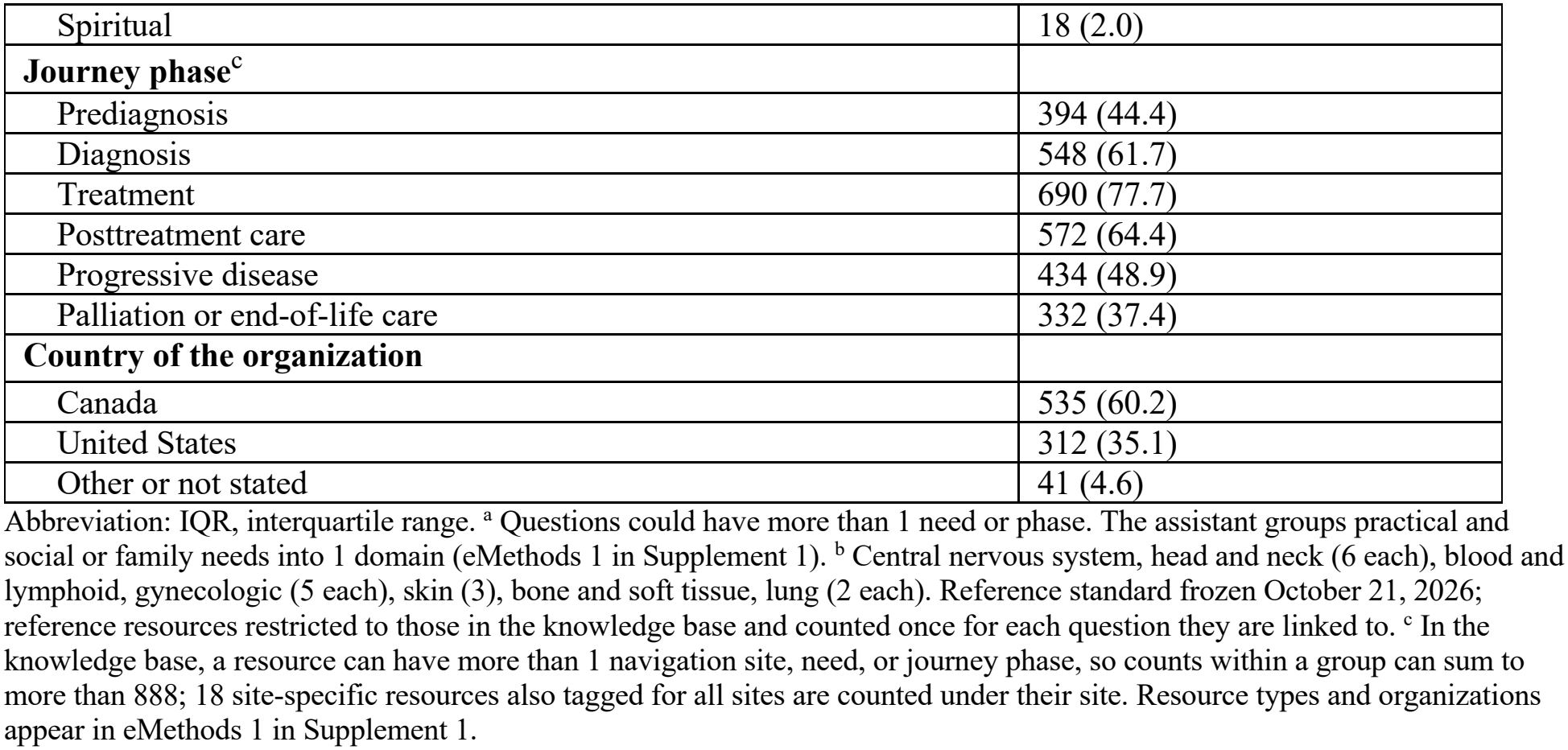
Characteristics of the Development Set and Knowledge Base.

| **Development set** | **No. (%) of questions** |
|---|---|
| Questions | 100 (100) |
| Reference resources, total No. | 814 |
| Reference resources per question, median (IQR) [range] | 8 (5-10) [3-24] |
| Questions with ≥5 reference resources | 85 (85) |
| **Supportive care needs**<sup>a</sup> |  |
| Informational | 59 (59) |
| Emotional | 27 (27) |
| Physical | 20 (20) |
| Practical | 15 (15) |
| Social or family | 12 (12) |
| Spiritual | 2 (2) |
| **Navigation site** |  |
| Tumor-agnostic | 24 (24) |
| Gastrointestinal | 17 (17) |
| Breast | 14 (14) |
| Genitourinary | 11 (11) |
| Other single site<sup>b</sup> | 29 (29) |
| More than 1 site | 5 (5) |
| **Journey phase**<sup>a</sup> |  |
| Prediagnosis | 21 (21) |
| Diagnosis | 13 (13) |
| Treatment | 46 (46) |
| Posttreatment care | 22 (22) |
| Progressive disease | 13 (13) |
| Palliation or end-of-life care | 6 (6) |
| All phases except prediagnosis | 3 (3) |
| **Knowledge base** | **No. (%) of resources** |
| Resources | 888 (100) |
| **Navigation site**<sup>c</sup> |  |
| Not specific to a site | 352 (39.6) |
| Gastrointestinal | 159 (17.9) |
| Genitourinary | 99 (11.1) |
| Gynecologic | 84 (9.5) |
| Blood and lymphoid | 73 (8.2) |
| Head and neck | 68 (7.7) |
| Breast | 50 (5.6) |
| Central nervous system | 25 (2.8) |
| Bone and soft tissue | 21 (2.4) |
| Lung | 21 (2.4) |
| Skin | 19 (2.1) |
| **Supportive care needs**<sup>c</sup> |  |
| Informational | 662 (74.5) |
| Physical | 217 (24.4) |
| Emotional | 183 (20.6) |
| Social or family | 147 (16.6) |
| Practical | 128 (14.4) |
| Spiritual | 18 (2.0) |
| **Journey phase**<sup>c</sup> |  |
| Prediagnosis | 394 (44.4) |
| Diagnosis | 548 (61.7) |
| Treatment | 690 (77.7) |
| Posttreatment care | 572 (64.4) |
| Progressive disease | 434 (48.9) |
| Palliation or end-of-life care | 332 (37.4) |
| **Country of the organization** |  |
| Canada | 535 (60.2) |
| United States | 312 (35.1) |
| Other or not stated | 41 (4.6) |

Abbreviation: IQR, interquartile range. <sup>a</sup> Questions could have more than 1 need or phase. The assistant groups practical and social or family needs into 1 domain (eMethods 1 in Supplement 1). <sup>b</sup> Central nervous system, head and neck (6 each), blood and lymphoid, gynecologic (5 each), skin (3), bone and soft tissue, lung (2 each). Reference standard frozen October 21, 2026; reference resources restricted to those in the knowledge base and counted once for each question they are linked to. <sup>c</sup> In the knowledge base, a resource can have more than 1 navigation site, need, or journey phase, so counts within a group can sum to more than 888; 18 site-specific resources also tagged for all sites are counted under their site. Resource types and organizations appear in eMethods 1 in Supplement 1.

### Architecture Design

The agentic RAG navigation assistant processes each patient question through 4 steps: intent identification, resource filtering, retrieval, and verification (Figure 1; eMethods 1 in Supplement 1). The assistant first uses an LLM (Llama 3 70B Instruct, Meta)^22^ to identify the question’s intent, including the navigation site, journey phase, and supportive care needs. The assistant uses these characteristics to filter the knowledge base, keeping resources that match the question’s navigation site and journey phase, as well as those that apply to all sites or phases. It then combines keyword-based (BM25)^23^ and semantic search (Qwen3-Embedding-0.6B, Alibaba)^24^ to retrieve relevant resources. To account for varied ways patients may phrase their needs, we supplemented each resource description with LLM-generated example patient questions (gpt-oss-120b, OpenAI).^25^ The assistant combines the results from both search methods and selects the 15 highest-ranked resources for verification.^26^

**Figure 1.**
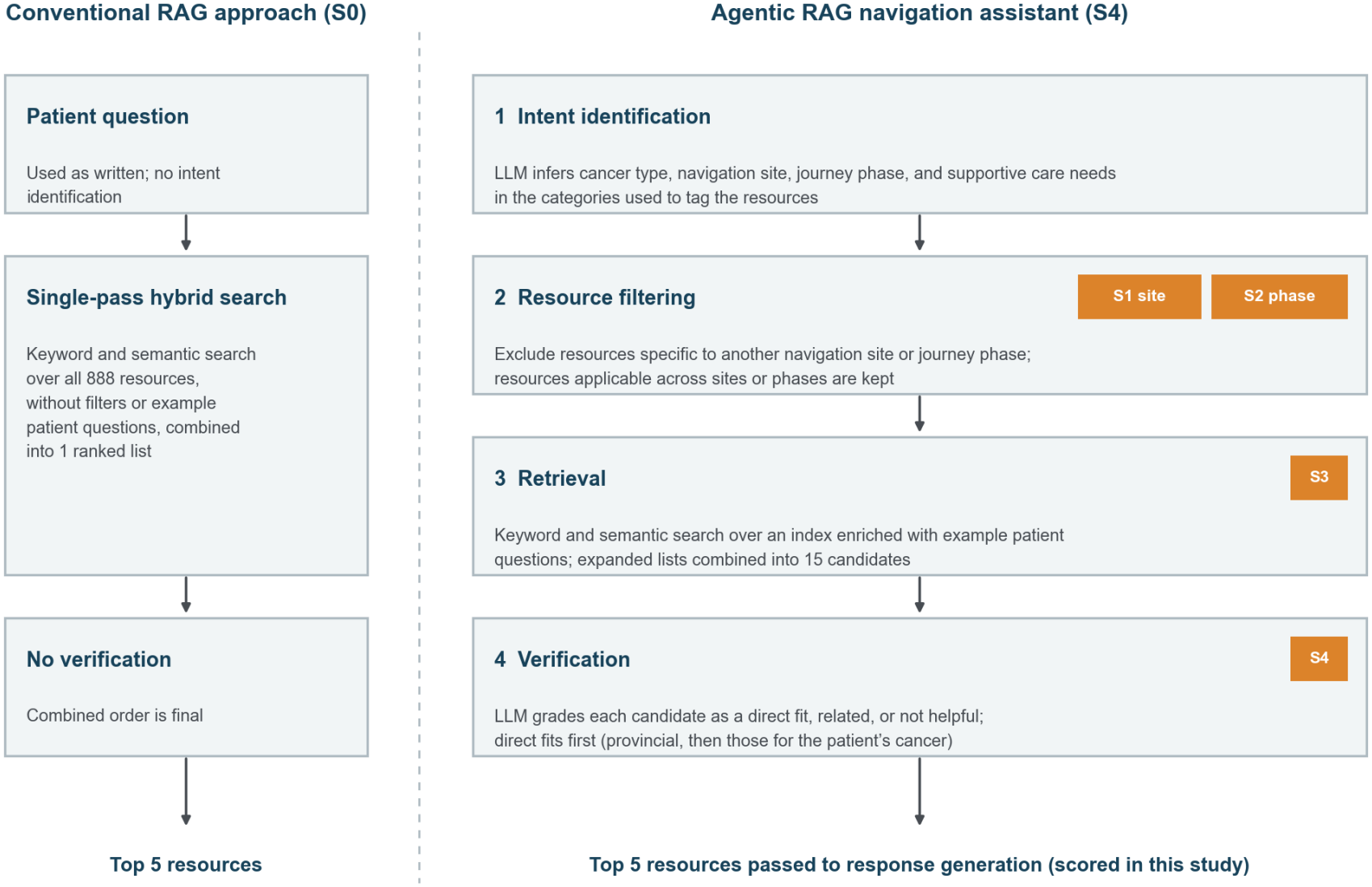
Conventional and Final Agentic Navigation Assistant Pipelines. Left, the conventional single-pass RAG approach of our previous study (S0), rerun on the current knowledge base; right, the final agentic navigation assistant (S4). Orange labels mark the stage at which each step of the cumulative path (S1-S4) changes the pipeline. Only the 5 highest-ranked resources were scored. LLM, large language model; RAG, retrieval-augmented generation.

The assistant then uses a second LLM (gpt-oss-120b, OpenAI)^27^ to assess how well each retrieved resource addresses the patient’s question based on its curated description and assigned categories. The model classifies each resource as a direct fit, related, or not helpful. The verification prompt incorporated principles that cancer care librarians and clinicians use when selecting appropriate resources for patients and contained no question-specific instructions. The assistant ranks direct-fit resources first, giving priority to provincial resources and those specific to the patient’s cancer, and passes the 5 highest-ranked resources to the response-generating LLM.

### Design Component Ablation

We examined how individual design components contributed to recommendation accuracy in 3 ways (Figure 1 and Table 2). First, we progressively extended the conventional single-pass RAG approach^12^ (S0) by adding a navigation-site filter (S1), a journey-phase filter (S2), example patient questions with an expanded candidate list (S3), and LLM-based verification (S4). Second, we modified individual components of the final assistant to determine how their removal or replacement affected accuracy. We evaluated these changes with and without verification to understand how components interacted. Third, we counted the questions in which a retrieved reference resource was not among the 5 recommended, separating retrieval from ranking failures. All configurations used the same intent classifications. Further details and additional configurations appear in eMethods 2 and eTables 1 to 3 in Supplement 1.

**Table 2.** Contribution of Design Components to Recommendation Accuracy.

| *A. Cumulative path (each row adds to the one above)* |  |  |  |  |  |
|  | **Configuration** | **Recall@3, %** | **Recall@5, %** | **Hit@1, %** | **Change, pp** |
|---|---|---|---|---|---|
| S0 | Conventional RAG approach (single-pass hybrid retrieval) | 64.0 | 58.6 | 79.0 | Reference |
| S1 | + Navigation-site filter | 69.3 | 65.0 | 84.0 | +5.3 |
| S2 | + Journey-phase filter | 73.7 | 68.6 | 86.0 | +4.3 |
| S3 | + Representation enrichment<sup>a</sup> | 77.3 | 70.1 | 87.0 | +3.7 |
| S4 | + LLM-based verification of 15 candidates (final) | 84.7 | 80.8 | 92.0 | +7.3 |
| *B. Single changes to the final configuration (S4)* |  |  |  |  |  |
|  | **Configuration** | **Recall@3, %** | **Recall@5, %** | **Hit@1, %** | **Change, pp** |
|  | Verification removed | 77.3 | 70.1 | 87.0 | −7.3 |
|  | Verification replaced by LLM-based reranker | 81.7 | 77.2 | 93.0 | −3.0 |
|  | Navigation-site filter removed | 84.0 | 78.8 | 90.0 | −0.7 |
|  | Journey-phase filter removed | 83.7 | 76.5 | 92.0 | −1.0 |
|  | Example patient questions removed | 83.3 | 77.1 | 91.0 | −1.3 |
|  | Needs filter added | 80.0 | 75.6 | 87.0 | −4.7 |

Abbreviations: LLM, large language model; pp, percentage points; RAG, retrieval-augmented generation. Recall@3 and Recall@5 are the proportions of reference resources retrieved within the top 3 and top 5 recommendations (denominator, the smaller of that number and the number of reference resources); Hit@1 is the proportion of questions for which the first recommendation was a reference resource. Change is in Recall@3 relative to the row above (A) or to S4 (B), calculated before rounding. <sup>a</sup> Expanded candidate lists and example patient questions in the index.

### Outcomes

The primary outcome was Recall@3, with Recall@5 and Hit@1 as secondary outcomes. We focused on the top 3 recommendations based on input from coauthors with lived experience of cancer (M.N., C.R.) and evidence that people attend mostly to the first results.^28,29^ We evaluated the 5 highest-ranked resources provided to the response-generating model. We considered a recommendation appropriate if its web address matched that of a reference resource. We excluded reference resources unavailable in the knowledge base. For each question, we calculated *Recall@k* as the number of reference resources among the top *k* recommendations divided by the smaller of *k* and the number of eligible reference resources.

Hit@1 measured the proportion of questions for which the highest-ranked recommendation matched a reference resource (eMethods 3 in Supplement 1).

### Metamorphic Testing

We used metamorphic testing^30^ to assess robustness to alternative wording. This method checks that a known change to the input alters the output only as expected; here, a rephrased question should lead to the same resources as the original. After the pipeline was frozen, we generated 400 rephrased questions (variants), which formed the metamorphic set. Each question was rewritten at 3 Flesch-Kincaid Grade Levels (low, ≤7; medium, >7 to <10; and high, 10-15) and as a search-style query (keywords with abbreviations and typos). Reading levels reflect differences in literacy and health literacy among patients and caregivers. Qwen3-235B (Alibaba) generated the variants using guidelines developed with a patient education specialist (D.P.). We manually reviewed all variants to ensure that the original intent and clinical context were preserved and the same reference resources remained applicable (eMethods 4 and eTable 4 in Supplement 1).

We evaluated 3 prespecified metamorphic relations: recommendation accuracy, resource overlap, and intent classification. For each variant type, we considered accuracy consistent if the lower bound of the 95% confidence interval (CI) for the change in Recall@3 exceeded −5 percentage points, with Recall@5 and Hit@1 as secondary measures. We assessed resource overlap using the Jaccard index for the top 5 recommendations and classification consistency by comparing the inferred navigation site, journey phase, and needs between original and rephrased questions.

### Commercial Chatbot Comparison

For qualitative comparison, we uploaded the knowledge base file to a commercial chatbot (ChatGPT, GPT-6 Sol, OpenAI) with web search enabled on December 18, 2026, and asked 12 development set questions (an advanced and a nonadvanced cancer question for each supportive care need) in new conversations, recording response time, whether named resources were knowledge base entries, and replies beyond navigation.

### Statistical Analysis

We computed 95% CIs with a percentile bootstrap over questions (5000 resamples), using paired resampling for differences between configurations and between original questions and their variants. These intervals reflect question sampling, not variation between LLM runs. Configurations S0 to S3 are deterministic, whereas those with verification or reranking can vary between runs. We ran each ablation configuration once; in metamorphic testing, we ran the original questions and variants 3 times each and averaged results for each question before resampling. As one check against overfitting, we also compared S4 with S0 in the 50 even-numbered questions, whose reference resources had not informed the final verification prompt. We report estimates with 95% CIs rather than P values, without adjustment for multiple comparisons, and used Python 3.12 (Python Software Foundation) and NumPy 2.2.

## Results

The 100 questions in the development set most often concerned informational (59), emotional (27), and physical (20) needs, and 24 were tumor-agnostic (Table 1). Each question was linked to a median of 8 reference resources (IQR, 5-10).

### Resource Recommendation Accuracy

Across the 100 questions, the agentic navigation assistant (S4) achieved higher recommendation accuracy than the conventional RAG approach (S0) (Recall@3, 84.7% [95% CI, 80.3%-88.7%] vs 64.0% [95% CI, 57.7%-70.3%]; difference, 20.7 percentage points; 95% CI, 15.0-26.3) (Table 2 and Figure 2A). The difference was similar in the 50 even-numbered questions (Recall@3, 84.7% vs 65.3%; 19.3 percentage points; 95% CI, 12.0-27.3). The assistant ranked an appropriate resource first for 92.0% of questions, compared with 79.0% for the conventional approach (Hit@1). Recall@5 was also higher (80.8% vs 58.6%).

**Figure 2.**
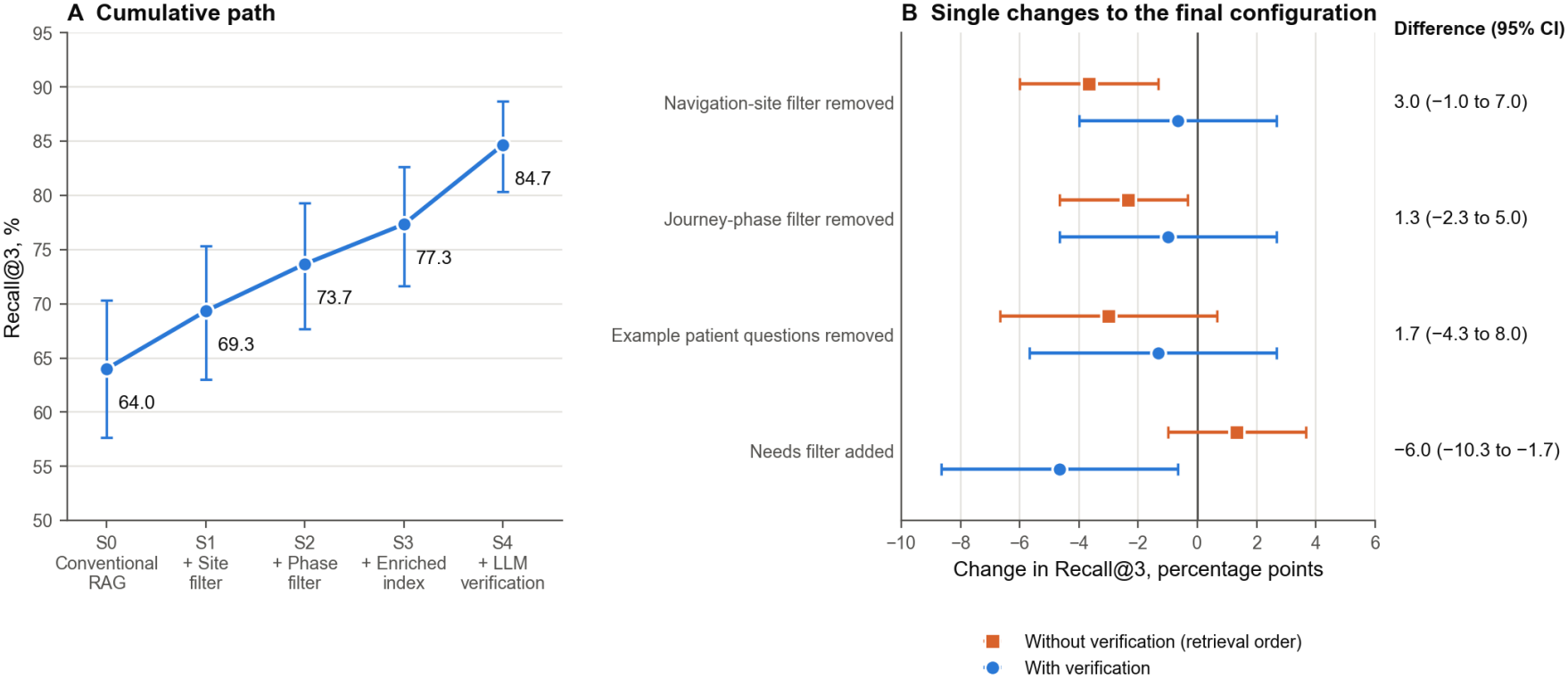
Contribution of Design Components. A, Recall@3 (primary outcome) along the cumulative path from the conventional RAG approach (S0) to the final configuration (S4). B, Change in Recall@3 when a single component of the final configuration is changed, without verification (retrieval order; squares) and with verification (circles). Values at right are the change with verification minus the change without verification. The vertical line indicates no change. Error bars indicate 95% CIs. LLM, large language model; RAG, retrieval-augmented generation.

Among the components evaluated, LLM-based verification of resource relevance yielded the largest improvement in Recall@3 (7.3 percentage points; 95% CI, 2.0-12.7), followed by filtering by navigation site (5.3 percentage points; 95% CI, 2.3-8.7), filtering by journey phase (4.3 percentage points; 95% CI, 2.0-6.7), and enrichment of resource representations (3.7 percentage points; 95% CI, 0.0-7.3). Adding example patient questions to resource descriptions accounted for 3.0 percentage points (95% CI, −0.7 to 6.7) of this last improvement.

### Retrieval and Ranking Errors

Reference resources were often among the 15 retrieved candidates but not in the top 5: in 47 of 100 questions, the assistant left out a retrieved reference resource but recommended a nonreference resource (eMethods 3 in Supplement 1). When we replaced verification with a language model that ranked candidates by relevance (listwise-LLM reranker), Recall@3 was lower (81.7% vs 84.7%), whereas Hit@1 was similar (93.0% vs 92.0%) (Table 2, panel B; eTable 2 in Supplement 1). A question rewriter, a second search for unaddressed intent (coverage step), and direct LLM selection from the filtered knowledge base did not improve accuracy (eTables 1 and 2 in Supplement 1).

### Curated Resource Descriptions

Replacing curated resource descriptions with LLM-generated descriptions reduced Recall@5 by 3.4 to 4.9 percentage points across 3 configurations (eTable 3 in Supplement 1).

### Performance With and Without Verification

The contribution of verification was not additive; it varied with the filters and other design components applied (Figure 2B). Adding a filter on supportive care needs had different effects depending on whether verification was present: without verification, Recall@3 did not clearly change (1.3 percentage points; 95% CI, −1.0 to 3.7), whereas with verification, it decreased by 4.7 percentage points (95% CI, 0.7-8.7; difference, −6.0 percentage points; 95% CI, −10.3 to −1.7). Removing the navigation-site filter, the journey-phase filter, or the example patient questions likewise reduced Recall@3 less with verification than without it (navigation-site filter, 0.7 vs 3.7 percentage points), although these differences were uncertain. We therefore selected the Table 2 configuration with the highest Recall@3 and Recall@5, which included verification but not the needs filter.

### Metamorphic Testing Evaluation Results

When we reran the original questions for metamorphic testing, Recall@3 was 85.5% (mean of 3 runs). Accuracy remained consistent when questions were rephrased at low and medium reading levels (changes in Recall@3, −1.3 [95% CI, −4.8 to 1.8] and −0.6 [95% CI, −3.4 to 2.1] percentage points, respectively) (Figure 3). However, the change at a high reading level was inconclusive relative to the prespecified margin (−2.3 percentage points; 95% CI, −5.8 to 0.9), and Recall@3 decreased for search-style queries (−6.9 percentage points; 95% CI, −11.0 to −3.0). Hit@1 decreased by 6.0 percentage points (95% CI, 1.7-10.3) at the high level and 10.7 (95% CI, 4.3-17.3) for search-style queries, whereas Recall@5 did not clearly change for any variant type. The top 5 recommendations overlapped less with those for the original question (Jaccard index, 0.54 to 0.67) than did 2 runs of the same question (0.80). For search-style queries, the decrease began at retrieval: the proportion of reference resources among the 15 retrieved candidates decreased by 4.9 percentage points (95% CI, 1.4-8.6), and the inferred navigation site matched that of the original question for 76% of queries compared with 86% to 88% at the 3 reading levels (eTable 5 in Supplement 1).

**Figure 3.**
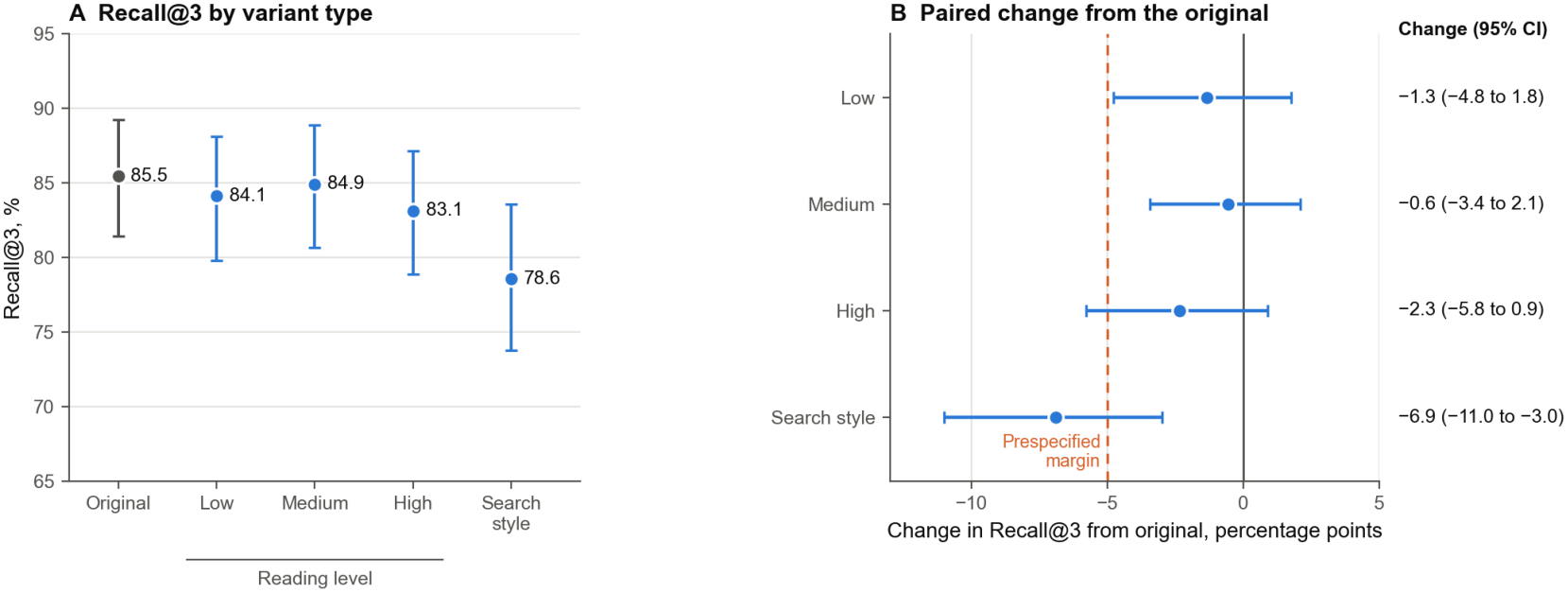
Accuracy on the Metamorphic Set of Rephrased Questions. A, Recall@3 for the original questions and each variant type; results for each question were averaged over 3 runs. B, Paired change in Recall@3 from the original questions. The solid vertical line indicates no change, and the dashed line indicates the prespecified margin of −5 percentage points. Error bars indicate 95% CIs. Construction of the variants is shown in eFigure 1 in Supplement 1.

### Commercial Chatbot Responses

The commercial chatbot took a median of 82 seconds to reply vs about 20 to 25 seconds for the assistant; 12 of the 44 resources it named were not knowledge base entries, 5 of 12 replies gave unverified web contact details, and 5 offered clinical information, such as survival rates or symptom management (eTable 6 in Supplement 1).

## Discussion

In this cross-sectional study, an agentic RAG navigation assistant identified appropriate resources from a hand-curated knowledge base of 888 resources across cancer types more accurately than a conventional RAG approach, with LLM-based verification contributing the largest improvement. On the questions rephrased after the pipeline was frozen, accuracy remained consistent at low and medium reading levels but declined for search-style queries.

Our previous evaluation^12^ identified ranking, rather than retrieval, as the main challenge, motivating an architecture that evaluates retrieved resources before recommending them.

Although this approach improved recommendation accuracy, appropriate resources were still often retrieved but not ranked among the top 5. Evaluating each resource individually against the patient’s question yielded numerically higher Recall@3 than a listwise LLM-based reranker,^13^ although both approaches performed similarly for the highest-ranked recommendation. These findings suggest that ranking retrieved resources is the next priority.

The contribution of individual components depended on their interactions with other components. For example, filtering resources by supportive care needs reduced accuracy when LLM-based verification was present, but had no clear effect in its absence. Similarly, navigation-site filtering contributed substantially when introduced into the conventional approach, but had little effect when removed from the final architecture. Design components should therefore be evaluated both individually and within the overall system. Replacing human-written resource descriptions with LLM-generated ones also reduced accuracy, suggesting that human-written descriptions add value.

Three features may matter in practice. First, people seeking information tend to favor higher-ranked results,^28^ so the improvement in Hit@1 from 79.0% to 92.0% may be particularly important. Second, the assistant recommends only vetted resources; in a small comparison, a commercial chatbot given the same knowledge base replied more slowly, named nonentry resources, gave unverified contact details, and offered clinical information. Third, a single assistant offers practical and equity advantages: a cancer center maintains 1 system, 352 of the 888 resources (39.6%) apply to any cancer, and people with less common cancers are served, not only those with the common cancers targeted previously.^6,9–11^

Rephrasing at 3 reading levels tested what new questions could not: whether people who express the same needs in different words receive comparably accurate recommendations. The consistency of recommendation accuracy across low and medium reading levels is encouraging; consumer health questions posted online averaged grade 6 to 9.^31^ However, the decline in accuracy for search-style queries highlights a remaining limitation of the architecture. This decline originated during retrieval rather than ranking, as reported for misspelled queries in neural retrieval.^32^ Query refinement and spelling correction may help address this.

## Limitations

First, the 100 questions originated from a single institution and informed both system development and evaluation, potentially overestimating performance. Similarly, the reference resources for the 50 odd-numbered questions informed the final verification prompt. The rephrased questions tested robustness to wording, not new topics; we plan a next study to assess resource coverage across a broader question set. Second, configurations incorporating LLM-based verification were evaluated only once in the component analysis, limiting our ability to distinguish smaller differences in accuracy from run-to-run variation. Third, errors in intent classification may have excluded appropriate resources before retrieval and ranking (eTable 7 in Supplement 1). Fourth, our outcomes measured agreement with a reference standard rather than the accuracy, safety, or usefulness of generated responses, and we did not evaluate resource quality or whether the assistant improved patients’ access to resources, which we plan to assess with patients using the Continuous Evaluation of Evolving Behavioral Intervention Technologies framework.^33^ Fifth, the questions were purposively selected from English-language library inquiries, so they may not represent all people with cancer.

## Conclusions

In this cross-sectional study, an agentic RAG navigation assistant choosing among 888 vetted resources recommended appropriate resources more accurately than conventional RAG and remained accurate across low and medium reading levels. The findings suggest that a single assistant could serve people with any type of cancer and may inform designs in other areas of medicine that recommend from many resources, although evaluation in clinical settings is needed before routine use.

## Article Information

### Conflict of Interest Disclosures

Dr Nunez reported receiving grants from the Canadian Cancer Society and the BC Cancer Foundation and in-kind cloud computing credits from Amazon Web Services during the conduct of the study, and grants from Pfizer Canada, the University of British Columbia, the Natural Sciences and Engineering Research Council of Canada, the National Research Council Canada Industrial Research Assistance Program, and Mitacs (with industry partner Sozo Intuition Systems) outside the submitted work. Dr Hasan reported receiving a University of British Columbia AI in Health Network Fellows Award during the conduct of the study. Dr Bates reported receiving grant funding from Pfizer to BC Cancer outside the submitted work. No other disclosures were reported.

### Funding/Support

This study was supported by a Canadian Cancer Society Emerging Scholars Research Grant (708875), the BC Cancer Foundation, a University of British Columbia AI in Health Network Fellows Award, and in-kind cloud computing credits from Amazon Web Services.

### Data Sharing Statement

The 100 development questions, with their annotations and reference resources (October 21, 2026, version), the 400 rephrased questions, the knowledge base of 888 resources (titles, URLs, and metadata tags), and the run outputs (per-question outputs, the scoring URL list, and model settings) will be made public with a separate benchmark publication, so that additional evaluations can be completed before the data are used to train LLMs. The questions were adapted from anonymized inquiries to the BC Cancer Library and rewritten to remove identifying details; the original inquiries are not shared. The prompts are provided in eMethods 1 in Supplement 1. The code is not publicly available because of intellectual property and security considerations for future clinical deployment.

### Additional Contributions

We thank Louisa Edwards, PhD (Department of Psychiatry, University of British Columbia), for reading and reviewing the manuscript, and Richard J. Wassersug, PhD (Department of Cellular and Physiological Sciences, University of British Columbia), for his review and input as a patient partner with lived experience of cancer. We also thank medical students Andrew Loe, Matthew Sha, and Leah T’ien (Faculty of Medicine, University of British Columbia), who rewrote the development set questions and linked the initial reference resources in our previous study^12^ as part of the Flexible and Enhanced Learning (FLEX) program of the University of British Columbia MD Undergraduate Program. Dr Edwards was compensated as the lab’s research manager, and Dr Wassersug for his work as a patient partner; the FLEX students were not compensated. We thank the BC Cancer Library for providing the anonymized WebQuery inquiries and for selecting and reviewing patient education materials, and the Canadian Cancer Society Cancer Information Programs team for vetting resources included in the knowledge base.

### Use of AI in Manuscript Preparation

The authors used Claude (Opus 5.5, Anthropic) from November to December 2026 to edit text for clarity and length and to check consistency across the text, tables, and supplement. Language models used in the study itself are described in Methods and eMethods 1. The authors reviewed all output and take responsibility for the content.

## Notes

### Author Declarations

The University of British Columbia - BC Cancer Research Ethics Board gave ethical approval for this work (H25-03615) and waived the requirement for informed consent for the secondary use of deidentified library inquiries.

