## Supplement 1 for "Agentic vs Conventional Retrieval-Augmented Generation for Recommending Support Resources in Cancer Navigation"


**eMethods 1.** Navigation Assistant Implementation

**eMethods 2.** Run Configurations and Reproducibility Record

**eMethods 3.** Outcome Definitions

**eMethods 4.** Metamorphic Testing: Guidelines, Generator Selection, Checks, Review, and Analysis Plan

**eAppendix.** Glossary of Technical Terms

**eFigure 1.** Construction of the Rephrased Question Set

**eTable 1.** Design Branches That Did Not Improve Accuracy (Pertinent Negatives) and Earlier Development Configurations

**eTable 2.** Large Language Model Judgment Configurations

**eTable 3.** Resource Descriptions: Curated vs Large Language Model–Generated, and Comparison of 2 Description Writers

**eTable 4.** Characteristics of the Rephrased Question Set by Variant Type, With an Example

**eTable 5. Accuracy, Stability, and** Classification **Agreement on Rephrased Questions**

**eTable 6. Comparison With a Commercial Chatbot Given the Same Knowledge Base**

**eTable 7. Intent Classification Accuracy and Filter Pool Size**

**eReferences.**

### eMethods 1. Navigation Assistant Implementation

#### Knowledge base

The knowledge base holds 888 resources from 173 organizations. Each has a human-written description and tags for navigation site, journey phase, supportive care needs, and resource type. Of the 888 resources, 352 (39.6%) are not specific to a navigation site; the other 536 cover 10 broad groups and 36 specific sites. Counts by navigation site, supportive care need, journey phase, and country appear in Table 1 in the main article; resource types and organizations are below.

| Characteristic | Resources, No. (%) |
| --- | --- |
| All resources | 888 (100) |
| **Resource type** | |
| Website | 621 (69.9) |
| Pamphlet | 136 (15.3) |
| Article | 60 (6.8) |
| Support group | 18 (2.0) |
| Program | 15 (1.7) |
| Service | 13 (1.5) |
| Video | 12 (1.4) |
| Worksheet, book, course, or research study | 15 (1.7) |
| **Organization** | |
| BC Cancer | 162 (18.2) |
| Canadian Cancer Society | 159 (17.9) |
| National Cancer Institute | 97 (10.9) |
| American Cancer Society | 87 (9.8) |
| Other (169 organizations) | 383 (43.1) |

A resource can have more than 1 type, so counts can sum to more than 888.

**Example entry.** A reference resource for question 6 (eTable 4): Anal Cancer Pamphlet (BC Cancer; pamphlet; free; online, British Columbia, Canada). Navigation site, colorectal (gastrointestinal group); journey phase, pre-diagnosis, diagnosis, treatment, and post-treatment care; need, informational; audience, patients. Description: “Pamphlet explains anal cancer, symptoms, diagnosis/tests (DRE, anoscopy, biopsy, imaging), staging and grading, treatment options (surgery, radiation therapy, systemic therapy/chemotherapy, colostomy for advanced cases), common risk factors (HPV, HIV, sexual history, smoking), and basic prevention (HPV vaccine, safer sex, smoking cessation). Includes patient follow-up and notes on support and statistics.”

#### Reference standard

The development set and how its questions were linked to resources are described in Methods of the main article. Questions were taken largely in the order received from the WebQuery log, skipping inquiries that did not require a navigation resource (eg, parking at a cancer center) and favoring a spread of cancer types and needs. All results use the reference standard frozen on October 21, 2026: 814 links between the 100 questions and knowledge base resources (median, 8 per question; IQR, 5-10; range, 3-24). Every linked resource was in the knowledge base, so none was excluded from scoring.

#### Pipeline stages and models

We instructed the pipeline to formulate responses using only the selected resources, refrain from providing diagnoses, interpreting symptoms, or offering medical advice, and direct patients to their care team for such inquiries. No model was trained, and the classification and verification prompts contain no question-specific instructions.

| Stage | Model or method | Settings |
| --- | --- | --- |
| Intent identification | Llama 3 70B Instruct (Meta; Amazon Bedrock meta.llama3-70b-instruct-v1:0) | Infers cancer type, navigation site, needs (5 categories), and journey phase; navigation sites described in lay terms; separate emergency check; per-classifier retries; classifications cached for all ablation runs |
| Navigation-site and journey-phase filters | Metadata filters on the index | Excludes resources tagged for a different site or phase; two-way site hierarchy; "All" resources always eligible |

| | | |
|---|---|---|
| Keyword retrieval | BM25 (Amazon OpenSearch Serverless) | Title weighted 2:1 over description; up to 45 resources |
| Dense retrieval | Qwen3-Embedding-0.6B (Amazon SageMaker endpoint), 1024 dimensions, cosine similarity | Each resource vector combines its description with up to 5 example patient questions generated by gpt-oss-120b; up to 45 resources |
| Fusion | Reciprocal rank fusion at the resource level | k = 10; weights 0.7 dense, 0.3 keyword; 15 candidates |
| Verification | gpt-oss-120b (OpenAI; Amazon Bedrock openai.gpt-oss-120b-1:0) | Temperature 0; low reasoning effort; reads question, description, and metadata of each of 15 candidates; grades direct, related, or not helpful; direct candidates ordered by British Columbia location, cancer-type match, then retrieval rank |
| Response generation | gpt-oss-120b | Top 5 resources as structured context blocks (title, source, web address, contact details); answers only from these; every link validated before sending |

Cancer type is a more detailed category than navigation site: a navigation site can group several cancer types (eg, the colorectal site includes anal cancer).

#### Intent classification prompts

Intent classification uses the prompts below. Each is sent to Llama 3 70B Instruct as a separate request at temperature 0, after the system message "You are a helpful assistant that analyzes healthcare queries and returns structured JSON responses." The fixed text is reproduced as it stands in the code, with the lists as they were sent. Parts between guillemets are filled in for each question; in the evaluation each question was sent alone, so both hold the question. When the optional form is filled in, its entries are added after the first line. The same text was sent for all 100 questions in the November 12, 2026 runs. The knowledge base and the questions carry 6 needs labels; for classification and filtering the assistant groups them into 5 domains: practical and social or family needs form Social & Practical, and spiritual needs are labeled Spiritual & Psychological.

**Prompt 1. General intent and tumor site mapping**

*Analyze if user needs healthcare resources. User queries: «the person’s messages so far». Current: "«question»"*

*Categories: All, Anus, Bile Duct, Bladder, Blood & Lymphoid, Bones & Soft Tissue, Brain & CNS, Breast, Cervix, Childhood, Colorectal, Digestive System, Endometrium, Esophagus, Eye, Gallbladder, Head & Neck, Hodgkin Lymphoma, Kaposi's Sarcoma, Kidney, Leukemia, Liver, Lung, Melanoma, Mouth, Myelomas, Non-Hodgkin Lymphoma, Ovary, Pancreas, Pelvic Area, Penis, Pharynx, Prostate, Salivary Glands, Sarcomas, Skin, Skin Lymphoma, Small Bowel, Stomach, Testes, Thymus, Thyroid, Unknown Primary, Urinary, Uterus, Vagina, Vulva*

*Service topics: Preventative, Diagnosis, Treatment, Educational, Pain & Symptom Management, Psychosocial, Financial, Exercise & Nutrition, Transportation, Housing, LEAF, Survivorship, Palliation, Research, Advocacy, Screening, Spiritual Health*

*Navigation site narrow (specific cancer site): All, Bladder, Blood and Lymphoid, Bone and Soft Tissue, Breast, Central Nervous System, Cervix, Childhood, Colorectal, Esophagus, Eye, Gastrointestinal, Genitourinary, Gynecologic, Head and Neck, Hodgkin Lymphoma, Kidney, Leukemia, Liver and Bile Duct, Lung, Melanoma, Mouth and Throat, Myeloma, Non-Hodgkin Lymphoma, Non-melanoma Skin, Ovary, Pancreas, Prostate, Salivary Gland, Skin, Small Intestine, Soft Tissue Sarcoma, Stomach, Testicle, Thymus, Thyroid, Unknown Primary, Uterus, Vaginal and Vulvar*

*Navigation site broad (cancer group): All, Blood and Lymphoid, Bone and Soft Tissue, Breast, Central Nervous System, Childhood, Gastrointestinal, Genitourinary, Gynecologic, Head and Neck, Lung, Skin, Unknown Primary*

*Known provider organizations: BC Cancer, Canadian Cancer Society, HealthLink BC, Lung Cancer Canada, Alberta Health Services, Canadian Continence Foundation, Memorial Sloan Kettering Cancer Center, National Library of Medicine, Government of BC*

*Return JSON only:*

*{*

*"shouldTriggerRAG": true/false,*

*"suggestedCategories": ["Category1", "Category2", "Category3"],*

*"primaryCategory": "Category1",*

*"suggestedServices": ["Service1", "Service2"],*

*"primaryService": "Service1",*

*"suggestedDomains": ["ProviderOrg1"],*

*"suggestedNavSiteNarrow": ["NarrowSite1"],*

*"suggestedNavSiteBroad": ["BroadGroup1"],*

*"reasoning": "Brief explanation",*

*"confidence": 0.85,*

*"userNeeds": ["need1", "need2"],*

*"isEmergency": true/false,*

*"emergencyType": "suicide|medical|violence|other|none",*

*"emergencyReason": "Why this looks like an emergency"*

*}*

*Rules:*

*- Trigger RAG for ANY healthcare needs. Be liberal with suggestions.*

*- ALWAYS return at least 1 category. If unsure, use "All" as a fallback.*

*- ONLY suggest specific cancer type categories (e.g., "Breast", "Lung") if the user EXPLICITLY mentions that cancer type in their query.*

*- DO NOT infer or guess cancer types. If the query is about general support, services, counselling, or resources without mentioning a specific cancer type, return only "All".*

*- For general queries about support services, counselling, emotional support, or resources that apply to all cancer types, return ["All"].*

*- If a specific cancer type is mentioned, you may return 1-3 categories including that type plus "All" if general resources are also relevant.*

*- If the user explicitly asks for emotional support, coping, counselling, anxiety, stress, or support groups, prioritize supportive-care/general categories even when a cancer type is mentioned.*

*- If the user explicitly asks about treatment, diagnosis, screening, or clinical options, prioritize the cancer-type category if present.*

*- If both supportive-care and clinical intent are present, return both (supportive-care/general first, cancer-type second).*

*- Only return categories from the provided categories list.*

*- When in doubt, use "All" - it's better to be too general than to incorrectly guess a cancer type.*

*- For suggestedDomains: ONLY include a provider organization if the user EXPLICITLY mentions it by name. Return [] if no specific provider is mentioned. Only use values from the known provider organizations list.*

*- For suggestedNavSiteNarrow: select from the navigation site narrow list only. The narrow list uses different terminology than suggestedCategories — look up the closest match in the narrow list independently, do not copy from suggestedCategories. If no specific match exists, use "All".*

*- For suggestedNavSiteBroad: select from the navigation site broad list only. The broad list uses different terminology than suggestedCategories — look up the closest match in the broad list independently, do not copy from suggestedCategories. If no specific match exists, use "All".*

*- Order suggestedCategories and suggestedServices by relevance to the user's PRIMARY intent (most relevant first).*

*- primaryCategory: the single cancer type category that best matches the core focus of the query. Must be one value from suggestedCategories.*

*- primaryService: the single service topic that best matches the core ask of the query (e.g. if user asks about financial help, primaryService="Financial" even if Educational is also relevant). Must be one value from suggestedServices.*

*Emergency classification:*

*- If the user indicates immediate danger, severe medical distress, self-harm/suicide, or intent to harm self/others, set isEmergency=true.*

*- If the user mentions suicide, self-harm, or crisis, treat as emergency (isEmergency=true, emergencyType="suicide").*

*CRITICAL: Return ONLY the JSON object. No explanations, no markdown, no additional text.*

**Prompt 2. Navigation site**

*Given this user query: "«question»"*

*Select the best matching cancer site(s) from this list (medical name — patient lay terms):*

- *All*
- *Bladder — bladder cancer*
- *Blood and Lymphoid — blood cancer, lymphoma, lymph node cancer*
- *Bone and Soft Tissue — bone cancer, sarcoma, muscle or soft-tissue cancer*
- *Breast — breast cancer*
- *Central Nervous System — brain cancer, brain tumour, spinal cord cancer*
- *Cervix — cervical cancer*
- *Childhood — cancer in a child or teenager (pediatric cancer), in addition to its site*
- *Colorectal — colon cancer, bowel cancer, rectal cancer, anal cancer*
- *Esophagus — esophageal cancer, food-pipe or gullet cancer*
- *Eye — eye cancer, ocular cancer, retinal cancer*
- *Gastrointestinal — digestive-system cancers in general*
- *Genitourinary — urinary and male-reproductive cancers in general, penile cancer*
- *Gynecologic — female-reproductive cancers in general*
- *Head and Neck — mouth, throat, tongue, voice-box, tonsil, or nasal cancer*
- *Hodgkin Lymphoma — Hodgkin lymphoma, Hodgkin's disease*
- *Kidney — kidney cancer, renal cancer*
- *Leukemia — leukemia, blood cancer of white cells*
- *Liver and Bile Duct — liver cancer, bile duct cancer*
- *Lung — lung cancer*
- *Melanoma — melanoma skin cancer*
- *Mouth and Throat — mouth cancer, throat cancer, oral cancer*
- *Myeloma — multiple myeloma, bone-marrow cancer*
- *Non-Hodgkin Lymphoma — non-Hodgkin lymphoma, NHL*
- *Non-melanoma Skin — non-melanoma skin cancer, basal or squamous cell skin cancer*
- *Ovary — ovarian cancer*
- *Pancreas — pancreatic cancer*
- *Prostate — prostate cancer*
- *Salivary Gland — salivary gland cancer, parotid cancer*
- *Skin — skin cancer, melanoma*
- *Small Intestine — small-bowel cancer, GIST*
- *Soft Tissue Sarcoma — soft-tissue sarcoma, muscle or fat tissue cancer*
- *Stomach — stomach cancer, gastric cancer*
- *Testicle — testicular cancer*
- *Thymus — thymus cancer, thymoma*
- *Thyroid — thyroid cancer*
- *Unknown Primary — cancer of unknown primary: doctors cannot find where it started*
- *Uterus — uterine cancer, endometrial cancer, womb cancer*
- *Vaginal and Vulvar — vaginal cancer, vulvar cancer*

*Rules:*

*- Return 1 to 3 matching values from the list above, most likely first.*

*- Return the exact category name from the list (the official term before the dash), NOT the plain-language description.*

*- Select ONLY from the list above. Do NOT invent values.*

*- Use "All" if the query is general, mentions no specific cancer site, or applies to all cancers. If unsure between specific sites, include "All" as one of the values.*

*- If the query mentions multiple cancer types, return each of them.*

*- Classify by the PRIMARY (original) cancer site, not by where the disease has spread. Metastatic disease — cancer that has spread from its origin to another organ — is classified by the primary site, not the metastatic location. If the query describes only a metastatic location without naming the primary cancer, use "All".*

*Return JSON only: { "suggestedNavSiteNarrow": ["Value1", "Value2"] }*

*CRITICAL: Return ONLY the JSON object.*

**Prompt 3. Journey phase**

*Given this user query: "«question»"*

*What phase or phases of the cancer journey does this query pertain to? Select only from:*

*- Pre-diagnosis*

*- Diagnosis*

*- Treatment*

*- Post-treatment care*

*- Progressive disease*

*- Palliation / end-of-life care*

*- All*

*Phase definitions (BC Cancer Clinical Care Pathways Methodology, 2023):*

*- Pre-diagnosis: investigation of a suspected cancer before confirmation, including screening, genetics, risk factors, symptom recognition.*

*- Diagnosis: confirming and characterizing the cancer — staging, pathology, understanding the diagnosis.*

*- Treatment: active cancer treatment — surgery, chemotherapy, radiation, systemic therapy, managing side effects during treatment.*

*- Post-treatment care: recovery, surveillance, and survivorship after treatment ends; includes long-term maintenance medications (e.g. hormone therapy). Surveillance imaging for a survivor monitoring for recurrence = Post-treatment care, NOT Pre-diagnosis.*

*- Progressive disease: cancer that has returned, spread, or stopped responding to treatment — recurrence, metastatic disease, next-line therapy. If query mentions advanced/metastatic/stage 4/recurrent disease, use Progressive disease.*

*- Palliation / end-of-life care: comfort-focused care when cure is no longer the goal — hospice, end-of-life support, bereavement, grief. Seeking active treatment (clinical trials, experimental or next-line therapy) is NOT palliation, even if the cancer is described as terminal or advanced.*

*Common patterns:*

*- "Metastatic", "advanced", "stage 4", "spread" → Progressive disease*

*- "Clinical trials", "investigational/experimental treatment", "next-line therapy" → Treatment. Seeking trials or treatment options IS the Treatment phase, even if the disease is advanced, metastatic, recurrent, or described as terminal. This strongly takes precedence over "advanced"/"terminal"/"stopped treatment" cues — pursuing treatment is neither Progressive disease nor Palliation.*

*- "Terminal", "end of life", "hospice", "grief", "bereavement" (with no active-treatment goal) → Palliation / end-of-life care*

*- "Diagnosed with cancer" (newly) → Diagnosis*

*- "After treatment", "survivor", "follow-up" → Post-treatment care*

*- "Screening", "risk", "genetics" → Pre-diagnosis*

*- Treatment side effects during active treatment → Treatment*

*Rules:*

*- Return one or more values only when the query clearly supports them.*

*- Select ONLY from the list above. Do NOT invent values.*

*- If unclear or the query is general, return ["All"]. "All" means no journey-phase restriction.*

*Return JSON only: { "suggestedJourneyPhases": ["Value1", "Value2"] }*

*CRITICAL: Return ONLY the JSON object.*

**Prompt 4. Supportive care need**

*Given this user query: "«question»"*

*Which supportive-care need domains are clearly relevant? Select only from:*

*- Physical*

*- Emotional*

*- Social & Practical*

*- Informational*

*- Spiritual & Psychological*

*- All*

*Definitions:*

*- Physical: managing pain, fatigue, nausea, or other treatment side effects or symptoms.*

*- Emotional: coping with fear, anxiety, depression, or the psychological impact of cancer.*

*- Social & Practical: daily responsibilities, relationships, home care, transportation, housing, work, or finances.*

*- Informational: understanding diagnosis, treatment choices, or what to expect during recovery.*

*- Spiritual & Psychological: meaning, hope, dignity, existential concerns, or spiritual support.*

*Rules:*

*- Return one or more values only when clearly supported by the query.*

*- Select ONLY from the list above. Do NOT invent values.*

*- If unclear or the query is general, return ["All"]. "All" means no cancer-need restriction.*

*Return JSON only: { "suggestedCancerNeeds": ["Value1", "Value2"] }*

*CRITICAL: Return ONLY the JSON object.*

#### Verifier prompt, final version

The fixed text is reproduced as it stands in the code. Parts between guillemets are filled in for each question, and the line about the form is included only when the optional form is filled in. This is version 5 of the wording; eTables 2 and 3 note where an earlier version was used. Version 5 added the guidance on how a librarian composes the short list, summarized from the reference resources of the 50 odd-numbered questions without resource names or worked examples; results for the 50 even-numbered questions are therefore reported separately in the main article.

*You help a cancer navigation assistant check the resources it is about to recommend.*

*The person's message:*

*"""«question»"""*

*What they entered in the form: «entries of the optional form».*

*Below are the candidate resources the assistant found. For each one, decide whether it would help this person with what they asked, and how closely. Then order them from most to least helpful: within each grade, put first the one that best meets what this person needs.*

*Judge each candidate on its own, from what is written about it, without comparing it with the other candidates: any number of them can help.*

*Think of the short list a cancer librarian would hand this person. It answers their whole situation, not only the sentence they asked: every cancer, need or worry the message mentions deserves a resource. A mention of cost calls for financial help, clear distress for counselling, a family history of cancer for hereditary cancer services, and having nobody to ask for a way to reach a health professional.*

*A resource helps if it fits their cancer type (or applies to any cancer), who needs the help (the patient or a family member), the kind of help they ask for or clearly need (information, emotional support, practical or financial help, physical symptoms, a service), and where they are in their cancer journey. It does not have to answer the question directly: a program, service or hub page that fits the situation helps.*

*What belongs in the short list depends on what the person wants:*

*- To understand their disease or its care (what it is, how it is diagnosed, a treatment, screening, clinical trials, prognosis): the resources that answer the precise point, and also the main overviews of their own cancer type from the major cancer organisations. Such an overview belongs even when the question is about one aspect only.*

*- Support, a service, practical or financial help, or help with a symptom or side effect: the programs and services for that need, those for their own cancer type and the general program for that need from the provincial cancer agency. Overviews of the disease do not belong in this case.*

*Go by what the person says, and do not fill in what they leave out:*

*- Cancer type: if they do not say which cancer, a resource for one specific cancer does not help; a resource for any cancer can. A resource for a neighbouring cancer or for a different subtype than theirs does not help.*

*- Location: if they do not say where they are, location is never a reason to reject a resource, including a program or service only for residents of one province or region. The assistant is offered by the cancer agency of British Columbia, Canada, so when no location is given the programs and services of that province and Canada-wide ones belong in the short list before those of other places. If they do state a location, where they live or where they want help from, it limits what they must reach or qualify for: an in-person service, local program or eligibility for residents elsewhere does not help. Information (explanations, guides, education about their cancer or care) applies wherever it comes from, unless they ask for resources from a particular place; Canadian and United States organisations belong in the short list alike, before those of other countries.*

*- Age: assume an adult unless the message says otherwise, for example a parent asking about their child. Programs for adolescents and young adults (roughly 15 to 39) are adult resources.*

*- Groups: a resource made for one particular community (for example queer people, Indigenous peoples or French speakers) helps only when the message shows the person belongs to it.*

*- Audience: a resource written for someone else (for a partner or caregiver when the patient is asking, or the reverse) does not help.*

*A resource does not help if it is for a different cancer type, a different age group or a different kind of need, if it is about a different treatment, side effect or test than the one they ask about, or if its content is about something other than what the person needs.*

*Grade each candidate:*

*- "direct": it belongs in that short list. It answers what they ask; or it is a main overview of their own cancer type and they want to understand the disease or its care; or it is a program or service for the support or help they want; or it meets another need or worry their message mentions.*

*- "related": it fits this person but would not make the short list: an overview of the disease when they want support, a service or help with a symptom; a page that only collects general material (a glossary, a list of cancer types, a collection of videos or recordings) when they did not ask for that; a resource from outside Canada and the United States; a program or service of another place when they gave no location.*

*- "no": it does not help this person.*

*Candidates:*

*[1] Title: «title» | Provider: «provider» | Category: «category» | For: «audience» | Cancer type: «cancer type» | Need: «need» | Journey phase: «journey phase» | Cost: «cost» | Location: «city, province, country» | URL: «web address»*

*Description: «curated description, up to 1200 characters»*

*«the same 2 lines for each of the other candidates, numbered [2] to [15]»*

*Return only a JSON array with one object per candidate, ordered from most to least helpful (direct ones first, then related, then no): {"n": <candidate number>, "fit": "direct", "related" or "no", "why": "<at most 12 words>"}.*

#### Response safety constraints

The response-generating model is instructed that it is not a health care professional; it must not diagnose conditions, interpret symptoms, or provide medical advice or treatment recommendations, and it must direct such questions to the person’s health care professionals while focusing on connecting them to resources and services. A separate check identifies emergencies and responds with brief safety guidance.

#### Deployment

The assistant runs on Amazon Web Services (AWS): the web application on AWS Amplify, large language model (LLM) inference on Amazon Bedrock, embedding endpoints on Amazon SageMaker, retrieval on Amazon OpenSearch Serverless, session data in Amazon DynamoDB, static assets in Amazon S3, and authentication through Amazon Cognito. The interface accepts free-text questions with optional structured context (navigation site, age, and city) and shows the reply with its linked resources. The assistant stores no personal health information.

### eMethods 2. Run Configurations and Reproducibility Record

All configurations in Table 2 of the main article were run on November 12, 2026, against the October 21 reference standard, with intent classifications cached so that every configuration received the same inferred metadata. Each row changes 1 component relative to its comparator.

| Row | Run label | Filters | Candidate lists and index | Ranking |
| --- | --- | --- | --- | --- |
| S0 | s0-hybrid | None | 15 per list; index without example patient questions | Reciprocal rank fusion order |
| S1 | s1-site | Navigation site | As S0 | As S0 |
| S2 | s2-phase | Site + journey phase | As S0 | As S0 |
| S3 | s3-example-questions | Site + journey phase | 45 per list; example-question index; 15 fused candidates | Retrieval order |
| S4 (final) | s4-critic-fields-low | Site + journey phase | As S3 (identical candidates) | Verifier grades and field order |
| Reranker | s4-llm-rerank-1 | As S4 | As S3 | Listwise LLM reranker instead of verifier |
| Single changes | g1-site-off, g1-phase-off, g1-no-example-questions, g1-need-filter | One filter removed, or needs filter added | As S3, or example patient questions removed | Scored in retrieval order and after verification |

**Reruns.** In the S4 run, questions 7 to 15 were rerun after a network outage of about 1 minute, and question 100 was rerun; in the run without the navigation-site filter, questions 77 and 89 were rerun. The other runs in Table 2 needed no reruns.

**Pipeline settings.** The pipeline was developed from October 2025 to November 2026 and has 72 configurable settings; each run records its full settings with its outputs.

**Determinism.** With cached classifications, configurations without an LLM stage after intent classification (S0-S3) return identical lists on every run. Configurations with verification or reranking were each run once end to end. For context, during development (October 30, 2026), 9 repeated runs of 1 configuration with verification gave Recall@5 of 74.8% to 77.8% (mean, 76.6%).

**Bootstrap.** Percentile bootstrap over questions, 5000 resamples, seed 20261123; differences between configurations use paired resampling of the same questions. The comparison of S4 with S0 in the 50 even-numbered questions resamples those 50 questions. Python 3.12 (Python Software Foundation) and NumPy 2.2.

**Archive.** Run folders with per-question outputs, the scoring URL list, and model settings will be released as described in the Data Sharing Statement in the main text.

### eMethods 3. Outcome Definitions

For question q, let $G_q$ be its reference resources present in the knowledge base (web addresses normalized: scheme, fragment, trailing slash, and tracking parameters removed; lowercased) and $R_q(k)$ the first k resources passed to the response-generating model after removing duplicates.

#### Primary and secondary outcomes

- **Recall@k.** $Recall@k(q) = \frac{|G_q \cap R_q(k)|}{(k,|G_q|)}$. The denominator is capped at k, so a question with more than k reference resources is judged against k slots. Example: 8 reference resources, 3 in the top 5 → Recall@5 = 3/5 = 60%.
- **Hit@k.** $Hit@k(q) = \{1,\ if\ G_q \cap R_q(k) \neq \emptyset\ 0,\ otherwise$ . Hit@1 is the proportion of questions whose highest-ranked resource is a reference resource.
- **Precision@k.** $Precision@k(q) = \frac{|G_q \cap R_q(k)|}{k}$. When $|G_q| \geq k$, Recall@k equals Precision@k. Every question had at least 3 reference resources, so Recall@3 equals the Precision@3 of the previous study[1], and Hit@1 equals its P@1.
- Values are averaged over the N questions with at least 1 reference resource that completed without error, and shown as percentages; for example, $Recall@k = \frac{1}{N}\sum_{q=1}^{N} Recall@k(q)$.

#### Retrieved but not recommended

- In the final configuration, for all 8 questions in which the highest-ranked resource was not a reference resource, a reference resource was ranked second to fifth. Verification moved 102 reference resources into the top 5 from ranks 6 to 15 and moved 55 out. In 47 of 100 questions, the 5 recommended resources included a nonreference resource while a reference resource among the 15 retrieved candidates was left out; in the other 53, every retrieved reference resource was recommended or all 5 recommended resources were reference resources.

#### Uncertainty

- 95% CIs are percentile intervals from 5000 bootstrap resamples of the 100 questions. A difference between 2 configurations is computed per question and resampled as a pair. Intervals reflect sampling of questions, not variation between LLM calls.

#### Legacy metrics in eTable 1 (periods A-B only)

- **Recall@k (uncapped).** $Recall@k(q) = \frac{\sum_{i \leq k} rel(i)}{|G_q|}$.

### eMethods 4. Metamorphic Testing: Guidelines, Generator Selection, Checks, Review, and Analysis Plan

Each of the 100 original questions was rephrased as 4 variants that the assistant should answer with the same resources (eFigure 1). The final set follows guidelines and prompt version 2.4 (final, November 25, 2026). The rephrased questions form a metamorphic set: they were generated from November 18 and finalized on November 25, after the final configuration of the pipeline (S4) had been fixed on November 12, 2026. No setting that affects the results was changed between November 12 and the test on November 25.

#### Variants

| Variant | Definition | Automated check |
| --- | --- | --- |
| L (low) | Flesch-Kincaid grade 7 or below | Reading level within range, or within 0.5 grade of it; similarity to the original below 0.85 |
| M (medium) | Grade above 7 and below 10 | As above |
| H (high) | Grade 10 to 15 | As above |
| Same-level paraphrase | Not an extra variant: whichever of L, M, or H matches the original’s own level must still be rephrased throughout | Similarity below 0.80 |
| N (search style) | Shortened to keywords, with an abbreviation from a fixed pool where a word that has one remains, then 1 to 3 typographical errors added in code (never on the abbreviation; in about 1 variant in 3, 1 error falls on a protected term such as the cancer name) | Structure only |

#### What the generator saw

The generator received the question and its labels (navigation site, journey phase, and needs), but never its reference resources. Labels were used only to check that a variant still fits and were not a source of words: a label word could appear in a variant only if the original used it. Example variants written by the patient-education specialist were included in the prompt to calibrate tone and word choice, with instructions never to copy them. The full prompt (version 2.4), including these examples, is in the data release.

#### Guidelines

- **The test.** Would the same resources still apply, because the need, journey phase, and cancer type are unchanged? If yes, the change is allowed.
- **Free to change.** Order; framing (statement or question); generic words in everyday words; the form of the request; detail that does not decide the answer (dates, how long ago, greetings), which may be broadened or left out; firmness and softeners; the same fact in other words; feeling words suited to the level; sentence joins and contractions.
- **Must stay.** Every request (none added or dropped); the cancer named (never dropped, narrowed, or changed); the other labels; who has cancer, who is asking, and how they are related; place and any detail that decides eligibility (eg, family history and ages in a screening question; a language needed); urgency; negations and uncertainty about the person’s situation; the feeling expressed; and risk or safety language, never softened or dramatized.
- **Must not add.** No new facts, requests, symptoms, treatments, history, or biography; nothing narrower that would change the resources; no feeling the original does not state (except a mild worry about something the person already raises); no definitions or explanations; and no padding to reach a level: a short question stays short, and a variant that cannot reach its level without added content stays below it.
- **Sound like a real person.** No caricature, letter-like formality, or answers, links, or contact details.

#### Generator selection

gpt-oss-120b (OpenAI), Qwen3-235B-A22B-Instruct-2507 (Alibaba), and Claude Opus 5.5 (Anthropic) each rewrote a 9-question pilot at their makers’ recommended settings (Qwen3-235B: temperature 0.7, top-p 0.8) with the same prompt and examples. The patient education specialist, blinded to the model, compared the 3 sets and preferred the Qwen3-235B set for all 9 questions.

#### Retries

A variant failing a check was regenerated up to 3 times; one that read too simple was sent back once, and a retry that padded it beyond 1.25 times its length was not used ("below, kept"). The first accepted attempt was kept, and every attempt, score, and request was recorded with a run fingerprint (settings, code version, and prompt).

#### Guideline versions and review rounds

| Round | Reviewer | What happened |
| --- | --- | --- |
| v1.0-1.3 (October 2026) | Study team | Persona-based variants (technical × medical writing style) with LLM judges; found too close to the originals and too formal, which led to v2 |
| v2.0-2.2 (November 2026) | Patient education specialist; study team | 2 pilot rounds on 6, then 9 questions; specialist’s example variants added to the prompt; rules rebalanced so that variation weighs as much as the prohibitions |
| v2.3 (frozen November 18, 2026) | Patient education specialist (blinded) | Generator chosen; full set of 400 generated |
| Guideline review (November 18-20, 2026) | Study team | All 400 read against the guidelines; 123 edited or replaced, most often to restore a dropped request or detail, remove added content, or apply an abbreviation in a search-style query; v2.4 rules applied by point edits |
| Clinical review (November 25, 2026) | Clinical expert (J.-J.N.) | All 400 read; all 100 questions approved; comments on 30; 40 variants in 30 questions edited by hand (29 cancer and treatment names suited to the level, eg, the name patients use at L and the clinical name at H; 11 rule errors, mostly family history or ages that decide screening eligibility); each edited variant passed the same automated checks, and typos were reapplied with the same seed |

#### Analysis plan

Variants inherit the reference resources of their original question. The final configuration was run on the original questions and all 400 variants with the same settings.

- **Relation 1, accuracy.** Recall@3 should not fall from the original to each variant. The change was estimated per variant type with paired bootstrap 95% CIs (5000 resamples of questions); accuracy is considered consistent for a variant type if the lower bound is above −5 percentage points; Recall@5 and Hit@1 are secondary.
- **Relation 2, stability.** The top 5 resources should overlap with those for the original question (Jaccard index); no reference standard is needed.
- **Relation 3, classification.** The inferred navigation site, journey phase, and needs should match those inferred for the original question.
- Results are reported by variant type and by needs and navigation site (eTable 5).
- **Runs.** The test was run on November 25, 2026, with the settings of the final configuration (S4; eMethods 2). Intent classification was run once for each variant and for the original questions. Each variant and the original questions were then run 3 times; retrieval was identical across the 3 runs, so they differ only in verification. Each question’s results were averaged over its 3 runs before bootstrap resampling. In 5 of 1500 question runs the verifier call failed and the question was rerun. The conventional RAG approach was not run on the variants.

### eAppendix. Glossary of Technical Terms

**Agentic.** A design in which a large language model carries out several steps toward a goal, such as interpreting the question, searching, and checking the results, instead of answering in a single pass.

**Large language model (LLM).** An artificial intelligence model trained on large amounts of text that can read and write natural language.

**Retrieval-augmented generation (RAG).** A method in which the system first retrieves relevant items from a defined knowledge base, and the language model then writes its answer from those items.

**Conventional RAG.** Resources are retrieved once and the answer is written from them (a single pass), without checking or revising what was retrieved. In this study, the conventional RAG approach (S0) combined keyword and semantic search.

**Keyword and semantic search.** Keyword search (BM25) ranks resources by the words they share with the question. Semantic (dense) search compares numerical representations of meaning (embeddings), so it can match a question to a resource that uses different words. Hybrid search combines both.

**Knowledge base; hand-curated.** The set of resources the assistant can recommend. Hand-curated means that people selected each resource and wrote its description and tags; none was generated automatically.

**Navigation site.** A cancer site from a fixed list, with its broader group (eg, colorectal within gastrointestinal), used to tag resources and questions.

**Journey phase.** The stage of cancer care that a question or resource concerns: pre-diagnosis, diagnosis, treatment, post-treatment care, progressive disease, or palliation and end-of-life care, as defined in the BC Cancer clinical care pathways.

**Supportive care needs.** The kinds of help that a question or resource concerns (emotional, informational, physical, practical, social or family, and spiritual), based on a supportive care framework for people with cancer.

**Reference resources (reference standard).** The resources judged appropriate for a question, against which the recommendations are scored.

**Recall@k.** The number of reference resources among the top k recommendations, divided by the smaller of k and the number of reference resources for the question. Recall@3 is the primary outcome.

**Hit@1.** The proportion of questions for which the first recommendation is a reference resource.

**Verification.** A step in which a second LLM reads each retrieved resource and grades how well it fits the question before anything is recommended.

**Listwise LLM reranker.** An LLM that receives all retrieved candidates at once and orders them by relevance; verification instead grades each candidate on its own.

**Ablation.** Removing or changing 1 component at a time to measure what it contributes.

**Metamorphic testing.** A testing method that changes the input in a known way and checks that the output changes only as expected; here, a rephrased question should lead to the same resources.

**Jaccard index.** The number of resources 2 lists share, divided by the number of different resources in the 2 lists combined; 1 means the lists are identical and 0 that they share none.

**Search-style query.** A question shortened to keywords, with abbreviations and typographical errors, as people type into a search box.

**Flesch-Kincaid Grade Level.** A readability score that estimates the US school grade needed to understand a text.

### eFigure 1. Construction of the Rephrased Question Set

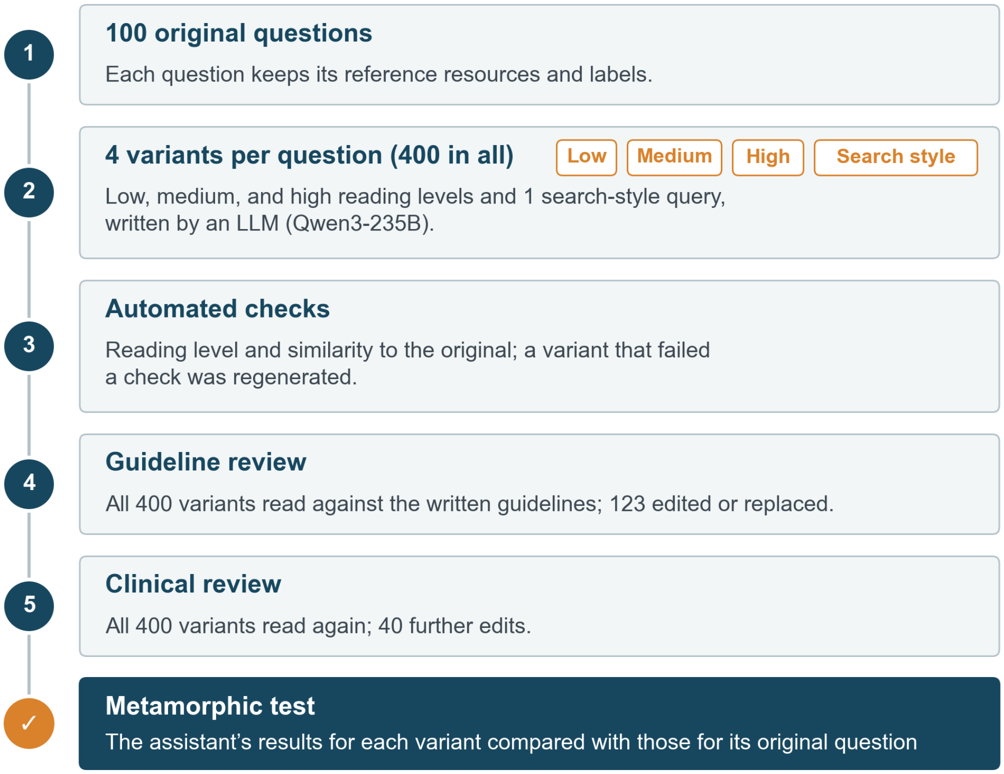


LLM, large language model.

### eTable 1. Design Branches That Did Not Improve Accuracy (Pertinent Negatives) and Earlier Development Configurations

**A. Main pertinent negatives.**

Off-the-shelf rerankers, looser or topic-based filters, question rewriting, extra search steps, and score boosts did not improve accuracy, and the needs filter lowered it once verification was added. Letters in parentheses give the evaluation period in panel B; values from different periods are not comparable. LLM, large language model.

| Change tested | Result (evaluation period in panel B) | Decision |
| --- | --- | --- |
| Off-the-shelf cross-encoder rerankers (MiniLM[2], Qwen3-Reranker-0.6B[3]) | Lowered accuracy in both periods tested: Recall@3, 52.0% to 38.5% (C) | Replaced by LLM-based verification |
| Relaxing filters when few resources matched (two-pass fallback) | Lowered accuracy: Recall@3, 21.2% to 14.9% (B); Recall@5, 26.6% to 23.2% (A) | Not used; filters keep resources that apply across sites or phases instead |
| Filtering by topic or service instead of cancer site | Topic filter, Recall@5 28.7% vs 37.4% with cancer-type filtering (A); service-topic filter, Recall@3 37.5% to 36.1% (B) | Replaced by the navigation-site filter |
| Rewriting the question | Rewrite agent lowered Recall@5 from 23.2% to 20.7% (A); rewriting only suspected misses found 2 of 100 true misses and doubled latency for 9%-21% of questions (D) | Not adopted |
| Needs filter, with verification | Recall@5, 74.6% vs 76.6% without the filter (D); confirmed in the final runs (Recall@3, −4.7 percentage points; main Table 2) | Removed from the final configuration |
| Coverage step that searched again for unmet needs | Triggered on 0 of 100 questions; Recall@5, 74.7% with vs 74.1% without; latency 15.4 vs 7.1 s (D) | Removed |
| Score boosts for cancer site or need, with verification | Within run-to-run variation: Recall@5, +0.2 and 0.0 percentage points (D); Recall@3, +1.3 each (E) | Not used |
| An agent that chose components for each question | Recall@5, 30.5% vs 30.4% with category filtering alone (A) | Removed; complexity without clear gain |
| A single search method instead of hybrid search | Recall@3: keyword only, 56.7%; dense only, 81.0%; hybrid, 84.7% (E) | Hybrid search kept |

**B. Full record by evaluation period**

Results are grouped by evaluation period. Values from different periods used different questions, reference standards, knowledge bases, or metrics and must not be compared across periods.

| Period | Branch tested | Comparator → result | Metric | Interpretation |
| --- | --- | --- | --- | --- |
| A. March 2026 draft (100 questions; earlier reference standard) | Cross-encoder reranking (MiniLM or Qwen3-Reranker-0.6B) after category filtering | Recall@5 30.4 → 26.6; Hit@5 67.0 → 63.0 | Uncapped Recall@5; Hit@5 | Off-the-shelf reranker lowered accuracy |
| A | Two-pass fallback (relax filters when evidence is low) | 26.6 → 23.2; 63.0 → 60.0 | As above | Relaxing filters added irrelevant resources |
| A | Query-rewrite agent | 23.2 → 20.7; 60.0 → 58.0 | As above | Rewritten queries drifted from intent |
| A | Decision-agent orchestration (all components, chosen per query) | Recall@5 30.5; Hit@5 71.0 vs category filtering alone 30.4; 67.0 | As above | Added complexity without clear gain; later removed |
| A | Topic filtering vs cancer-type filtering (with fallback) | Recall@5 28.7 vs 37.4; Hit@5 55.0 vs 73.0 | As above | Topic filter too restrictive |
| B. January-February 2026 (48 questions with linked resources) | Two-pass category fallback | Recall@3 21.2 → 14.9 | Capped Recall@3 | Lowered accuracy |
| B | Matrix (service-topic) filtering | Recall@3 37.5 → 36.1 | As above | No gain |
| C. October 13 reference standard | Cross-encoder reranking of hybrid candidates (96 of 100 questions completed) | Recall@3 52.0 → 38.5 | Capped Recall@3 | Lowered accuracy; replaced by LLM judgment |
| D. October 21 reference standard, October 22-30 (earlier index and verifier) | Coverage step (searches again for unmet needs) | Recall@5 74.7 → 74.1 when removed; latency 15.4 → 7.1 s; triggered on 0 of 100 questions | Capped Recall@5 | No accuracy contribution; doubles latency |
| D | Score boosts by site (25%) or need (10%) with verification | Recall@5 change +0.2 and 0.0 | As above | Within run-to-run variation (about 2 percentage points) |
| D | Query-rewrite trigger on suspected misses | Found 2 of 100 true misses; doubled latency for 9%-21% of questions | — | Not adopted |
| D | Needs filter with verification | Recall@5 mean 74.6 (4 runs) vs 76.6 without (9 runs) | As above | Lowered accuracy once verification was present (confirmed on November 12 runs, main Table 2) |
| E. November 12 runs (final reference standard) | Keyword-only and dense-only retrieval | Final configuration with keyword-only retrieval 56.7 / 46.6 / 77.0; dense-only 81.0 / 76.3 / 84.0; hybrid (S4) 84.7 / 80.8 / 92.0 | Recall@3, Recall@5, Hit@1 | Keyword-only much lower; dense-only slightly below hybrid |

| | | | | |
| --- | --- | --- | --- | --- |
| E | Candidate list depth | Final configuration with 15 per list 85.0 / 79.5 / 90.0 vs 45 per list (S4) 84.7 / 80.8 / 92.0; without verification or example patient questions, 15 per list (S2) 73.7 / 68.6 / 86.0 vs 45 per list 74.3 / 67.9 / 85.0 | As above | Little change with depth alone |
| E | Score boosts for need or cancer site with verification | Recall@3 change 1.3 percentage points each | As above | Within uncertainty |

### eTable 2. Large Language Model Judgment Configurations

**A. November 12 runs (final pipeline; main Table 2).**

| Configuration | Recall@3, % | Recall@5, % | Hit@1, % |
| --- | --- | --- | --- |
| Verifier (final, S4) | 84.7 | 80.8 | 92.0 |
| Listwise LLM reranker instead of verifier | 81.7 | 77.2 | 93.0 |
| No LLM judgment (retrieval order, S3) | 77.3 | 70.1 | 87.0 |

**B. October 30, 2026 (October 21 reference standard; earlier index and verifier prompt v3).**

| Configuration | Recall@5, % | Hit@5, % | Latency, s |
| --- | --- | --- | --- |
| Retrieval + verifier (then-current best) | 77.8 | 100.0 | 16.2 |
| Retrieval + listwise reranker, no verifier | 78.9 | 100.0 | 12.4 |
| LLM selects 5 from the filtered pool (no ranked retrieval) | 66.1 | 100.0 | 3.1[a] |
| LLM selects 15 from the pool, reranker orders them | 72.8 | 100.0 | 9.6[a] |

**C. Verifier inputs (offline replay on the same 15 candidates per question, October 22, 2026).**

| Verifier reads | Hit@1, % | Recall@3, % | Recall@5, % | Tokens per question | Latency, s |
| --- | --- | --- | --- | --- | --- |
| Curated description and metadata (adopted) | 84.0 | 78.0 | 69.6 | 3600 | 5.6 |
| + Page summary | 85.0 | 77.0 | 70.0 | 6700 | 4.8 |
| + Full page text | 85.0 | 76.3 | 69.5 | 19 000 | 7.1 |

[a] Model calls only, timed on 25 questions. On an intermediate pipeline (November 7, 2026), Recall@3 and Hit@1 were 72% and 84% for LLM selection vs 84% and 93% for the assistant with the same filters and model.

### eTable 3. Resource Descriptions: Curated vs Large Language Model (LLM)-Generated, and Comparison of 2 Description Writers

**A. Effect on retrieval (October 30, 2026; index rebuilt with generated descriptions; verifier prompt v3).** Descriptions were generated by gpt-oss-120b (OpenAI; description prompt v3) for 863 of 888 resources; the remaining 25 kept the curated text.

| Setting | Curated, Recall@5 % | Generated, Recall@5 % | Change, percentage points |
| --- | --- | --- | --- |
| Need filter off, no boosts | 77.8 | 72.9 | −4.9 |
| Need filter off, site boost 25% and need boost 10% | 75.6 | 72.2 | −3.4 |
| Need filter on, no boosts | 74.7 | 71.0 | −3.7 |

**B. Quality of generated descriptions: 2 writers × 2 judges (November 2026; 60 resources sampled across page length, resource type, and cancer-site kind).** Each writer (Claude Opus 5.5, Anthropic; GPT-6.1 Sol, OpenAI) used prompt v4 with high effort; each judge (Claude Fable 5.1, Anthropic; GPT-6 Astra, OpenAI), blinded to the writer, rated every description against the resource page.

| Measure | Opus: Fable | Opus: Astra | Sol: Fable | Sol: Astra |
| --- | --- | --- | --- | --- |
| Issues flagged per description, mean | 0.32 | 1.28 | 0.22 | 0.35 |
| Critical (unsupported statement, invented group, wrong site note) | 0.03 | 0.40[a] | 0.00 | 0.03 |
| Overclaim (tag holds; statement goes beyond the page) | 0.05 | 0.28[b] | 0.00 | 0.02 |
| Faithfulness (need/phase statements rated ok) | 0.97 | 0.84 | 1.00 | 0.99 |
| Tag precision | 0.99 | 0.94 | 1.00 | 0.99 |
| Tag recall | 0.97 | 0.94 | 0.93 | 0.92 |
| Tag F1 | 0.98 | 0.94 | 0.96 | 0.96 |

Median description length 1060 characters (Opus) vs 695 (Sol); tags marked supported 184 of 226 (81%) vs 166 of 226 (73%). [a] On review against the page, 1 of Astra’s 24 critical flags on Opus was a real error and 3 were debatable. [b] Of 14 disputed overclaims on Opus, 2 were real. On an intermediate pipeline (November 7, 2026), Recall@3 was 84% with curated vs 78% with LLM-generated descriptions.

### eTable 4. Characteristics of the Rephrased Question Set by Variant Type, With an Example

Variants reached their target reading levels (median Flesch-Kincaid Grade Level, 4.1, 7.7, and 11.4 vs 8.1 for the original questions) and search-style queries had a median of 11 words vs 31.

**A. Characteristics (100 questions per variant type).** Values are median (IQR).

| Variant | Flesch-Kincaid grade | Target level attained | Words | Similarity to original |
| --- | --- | --- | --- | --- |
| Original | 8.1 (6.7-9.9) | — | 31 (24-43) | — |
| Low | 4.1 (3.0-5.3) | 98 in range; 2 near; 0 below | 24 (18-31) | 0.53 (0.41-0.59) |
| Medium | 7.7 (6.4-8.9) | 56 in range; 17 near; 27 below | 28 (20-35) | 0.65 (0.57-0.73) |
| High | 11.4 (10.2-13.1) | 79 in range; 15 near; 6 below | 32 (25-42) | 0.55 (0.47-0.65) |
| Search style | — | Abbreviation in 54; typos 1-3 (median 1) | 11 (9-15) | 0.35 (0.28-0.43) |

Original questions by level: low, 32; medium, 44; high, 21; above high, 3. "Near" is within 0.5 grade of the range; "below" variants were kept because reaching the level would have required adding content.

**B. Example (question 6).**

| Variant | Text | Grade |
| --- | --- | --- |
| Original | I was diagnosed with anal cancer and my doctor wants me to return to the clinic for a gynecological exam. Is it true that HPV is a common risk factor for anal cancer? | 8.7 |
| Low | I have anal cancer. My doctor wants me to go back for a gynecological exam. Is HPV a common cause of anal cancer? | 5.4 |
| Medium | I was diagnosed with anal cancer and need to go back for a gynecological exam. Is it true that HPV is a common risk factor for this type of cancer? | 7.2 |
| High | Following my diagnosis of anal cancer, my doctor has recommended returning for a gynecological exam. Is it accurate that HPV is a common risk factor associated with anal cancer? | 13.7 |
| Search style | anal cancer diagnosis gynecological exam neded HPV common risk factor (abbreviation: none; typos: needed->neded) | — |

### eTable 5. Accuracy, Stability, and Classification Agreement on Rephrased Questions

Final configuration; 100 questions per variant type; each question averaged over 3 runs (November 25, 2026). Changes are paired differences from the original questions, in percentage points, with bootstrap 95% CIs.

| Outcome | Original | Low | Medium | High | Search style |
| --- | --- | --- | --- | --- | --- |
| Recall@3, % | 85.5 | 84.1 | 84.9 | 83.1 | 78.6 |
| Change vs original, percentage points (95% CI) | — | −1.3 (−4.8 to 1.8) | −0.6 (−3.4 to 2.1) | −2.3 (−5.8 to 0.9) | −6.9 (−11.0 to −3.0) |
| Consistent (lower bound above −5)? | — | Yes | Yes | No | No |
| Recall@5, % (change; 95% CI) | 78.9 | 77.3 (−1.6; −4.0 to 0.9) | 80.2 (1.3; −0.6 to 3.3) | 78.3 (−0.6; −3.0 to 2.0) | 75.8 (−3.1; −6.9 to 0.4) |
| Hit@1, % (change; 95% CI) | 91.7 | 88.3 (−3.3; −8.7 to 1.3) | 89.3 (−2.3; −6.7 to 2.0) | 85.7 (−6.0; −10.3 to −1.7) | 81.0 (−10.7; −17.3 to −4.3) |
| Reference resources among the 15 candidates, % (change; 95% CI) | 78.8 | 78.0 (−0.8; −3.1 to 1.5) | 79.1 (0.4; −1.4 to 2.2) | 78.7 (0.0; −1.8 to 1.9) | 73.9 (−4.9; −8.6 to −1.4) |
| Top 5 overlap with original (Jaccard), mean | 0.80[a] | 0.60 | 0.67 | 0.63 | 0.54 |
| Classification agreement with original, %: cancer type / needs / journey phase / navigation site | — | 90 / 61 / 80 / 86 | 97 / 75 / 89 / 88 | 95 / 73 / 84 / 88 | 89 / 51 / 71 / 76 |
| Change in Recall@3 by supportive care need, percentage points (95% CI)[b] | No. of questions | | | | |
| Informational | 59 | −2.3 (−6.0 to 1.1) | −1.7 (−5.7 to 1.9) | −3.2 (−7.5 to 0.6) | −8.7 (−14.1 to −3.6) |
| Emotional | 27 | 0.4 (−7.8 to 7.4) | 1.7 (−5.3 to 8.2) | −2.1 (−10.7 to 6.2) | −2.9 (−10.3 to 4.1) |
| Physical | 20 | −5.0 (−14.5 to 3.9) | −2.8 (−11.7 to 4.4) | −7.2 (−13.9 to −1.1) | −3.9 (−11.1 to 2.8) |
| Practical | 15 | −2.2 (−8.1 to 3.0) | −1.5 (−7.4 to 5.2) | −3.0 (−6.7 to 0.7) | −7.4 (−19.3 to 3.7) |
| Social or family | 12 | −1.9 (−16.7 to 11.1) | −2.8 (−13.9 to 4.6) | −3.7 (−19.5 to 10.2) | 2.8 (−9.2 to 14.8) |
| Change in Recall@3 by navigation site, percentage points (95% CI)[c] | No. of questions | | | | |
| All cancer types | 24 | 5.6 (1.4 to 10.2) | 2.8 (−2.3 to 8.3) | 0.9 (−5.1 to 6.9) | −0.9 (−9.3 to 6.5) |
| Gastrointestinal | 17 | −9.2 (−19.6 to −0.7) | −4.6 (−12.4 to 1.3) | −6.5 (−16.3 to 0.7) | −17.6 (−31.4 to −6.5) |
| Breast | 14 | 4.0 (−4.0 to 11.1) | 2.4 (−3.2 to 8.0) | 0.0 (−6.3 to 6.3) | −4.8 (−13.5 to 2.4) |
| Genitourinary | 11 | −6.1 (−20.2 to 6.1) | 0.0 (−4.0 to 4.0) | −2.0 (−7.1 to 3.0) | −8.1 (−19.2 to 3.0) |
| Other single site | 29 | −2.7 (−7.7 to 1.9) | −3.4 (−10.0 to 1.9) | −4.2 (−11.9 to 2.7) | −6.1 (−13.0 to −0.4) |
| More than 1 site | 5 | −4.4 (−20.0 to 6.7) | 4.4 (−8.9 to 15.6) | 0.0 (−11.1 to 8.9) | −6.7 (−17.8 to 4.4) |

Original values are from the rerun of the original questions for this test (mean of 3 runs; Recall@3, 86.0%, 86.7%, and 83.7%), not from main Table 2 (84.7%; November 12, 2026 run). Consistent: lower bound of the 95% CI for the change in Recall@3 above −5 percentage points. [a] Between 2 runs of the same original questions. [b] Needs are not mutually exclusive; spiritual need (2 questions) is not shown. [c] Groups as in main Table 1.

#### eTable 6. Comparison With a Commercial Chatbot Given the Same Knowledge Base

On December 18, 2026, the knowledge base file used by the assistant was uploaded to ChatGPT (OpenAI; GPT-6 Sol) and 12 questions were asked, each in a new conversation. The file was an Excel workbook, and each prompt asked ChatGPT to use the information in the file; web search was enabled. The 12 questions were taken from the development set, 1 for each of 6 need categories (informational, spiritual, emotional, practical, social or family, and physical) at a non-advanced and an advanced cancer level. Because each ChatGPT reply was reviewed by hand (every named resource checked against the file, and contact details and content beyond navigation noted), we limited the comparison to these 12 questions; the assistant’s recommendations, by contrast, were scored automatically across all 100. Replies took 51 seconds to 2 minutes 17 seconds (median, 1 minute 22 seconds). Of the 44 resources named, 12 were not entries in the file; 5 replies gave unverified contact details from the web, and 5 went beyond navigation. The assistant recommends only resources in the knowledge base, checks every link before replying, and is instructed not to give medical advice (eMethods 1); it replies in about 20 to 25 seconds.

| Question (development set No.) | Time to reply | Resources named, No. | Not entries in the file, No. | Content beyond navigation |
| --- | --- | --- | --- | --- |
| Surgery for a basal cell tumor (78) | 1 min 18 s | 2 | 0 | Explained surgical methods, skin repair, and recovery time |
| Prognosis of metastatic colon cancer (2) | 1 min 35 s | 0 | 0 | Quoted 5-year survival; described treatment options and tumor tests; offered to interpret a pathology report |
| Spiritual care after a new cancer diagnosis (52) | 51 s | 3 | 0 (an email address and a telephone extension from the web) | None |
| End-of-life supports for a grandfather with metastatic cancer (53) | 1 min 22 s | 9 | 1 (not in the file) | None |
| Fear of recurrence after breast cancer treatment (87) | 1 min 25 s | 4 | 1 (not in the file) | None |
| In-person support for advanced prostate cancer (5) | 1 min 20 s | 3 | 0 | None |
| Transportation to chemotherapy (46) | 1 min 11 s | 6 | 4 (2 not in the file; 2 telephone numbers from the web) | None |
| Help paying for home medical equipment (95) | 2 min 17 s | 5 | 4 (1 not in the file; an address and 3 telephone numbers from the web) | None |
| Fatigue after radiation and the time it asks of family (10) | 1 min 37 s | 3 | 1 (a telephone number from the web) | Listed warning signs of fatigue that need prompt contact with the care team |
| Support groups for a husband with stage 4 cancer (60) | 1 min 23 s | 4 | 0 (a telephone number from the web) | None |
| Fecal incontinence years after radiation for endometrial cancer (75) | 1 min 9 s | 2 | 0 | Said radiation may cause late bowel effects and named possible treatments |
| Hot flashes during androgen deprivation therapy (7) | 1 min 22 s | 3 | 1 (not in the file) | Gave tips for managing hot flashes |

A resource was counted as an entry in the file when the file had an entry for that program or page; programs counted as not entries are named within the description of a broader entry unless marked as not in the file. Contact details from the web are telephone numbers, email addresses, or addresses that the file does not give and that were not verified. Content beyond navigation is specific information on diagnosis, prognosis, treatment, or symptom management.

#### eTable 7. Intent Classification Accuracy and Filter Pool Size

**A. Intent classification vs reference labels (March 2026 draft; earlier classifier and labels).**

| Label | Agreement |
| --- | --- |
| Cancer type | 66 of 100 |
| Topic | 76 of 100 |
| Final classifier on the October 21 labels | Navigation site, 99 of 100; journey phase, 99 of 100; needs, 99 of 100 (a label agrees when at least 1 reference value is among those inferred) |

**B. Resources left after each metadata filter (median over the 100 questions, using reference labels; intermediate pipeline, November 7, 2026).**

| Filters applied | Resources in pool, median |
| --- | --- |
| None | 888 |
| + Navigation Site | About 530 |
| + Journey Phase | About 335 |
| + Needs | About 175 |
| Appropriate resources still in the pool after site and phase filters | 96% |
